# ECG foundation model embeddings identify elevated natriuretic peptide levels in type 2 diabetes

**DOI:** 10.64898/2026.12.15.26370559

**Authors:** Scott Widmann, Kehinde Idowu, Esther Olaleye

**Author notes:** Corresponding author: Scott Widmann.

## Abstract

Natriuretic peptide testing screens for early heart failure in type 2 diabetes mellitus (T2DM), but is underused. We asked whether an existing electrocardiogram (ECG) can identify elevated N-terminal pro-B-type natriuretic peptide (NT-proBNP). In 1,848 AI-READI development participants, we trained linear probes on frozen embeddings from xECG, a public foundation model, to estimate NT-proBNP. In 339 test-set participants, the estimate had an area under the receiver operating characteristic curve (AUROC) of 0.802 for NT-proBNP ≥125 pg/mL, and its correlation with NT-proBNP was 0.377 after adjustment for clinical factors, including kidney function and heart rate. Among 169 participants with medication-treated T2DM, its AUROC was 0.829, against 0.676 for WATCH-DM, a heart failure risk score. In external validation in 13,818 MIMIC-IV hospital patients in sinus rhythm, it had an AUROC of 0.836 and, in those with diabetes, was associated with ejection fraction below 50%. Existing ECGs could help prioritize NT-proBNP testing in T2DM.

## Introduction

Heart failure is a common complication of diabetes that often goes unrecognized until symptoms appear, by which point structural heart disease is already established. The American Diabetes Association therefore recommends that clinicians consider measuring a natriuretic peptide such as N-terminal pro-B-type natriuretic peptide (NT-proBNP),^1,2^ which increases when the heart is under strain.^3^ In a randomized trial in type 2 diabetes mellitus (T2DM) without known cardiac disease, patients with NT-proBNP above 125 pg/mL who received intensified treatment with renin-angiotensin system antagonists and beta-blockers had fewer hospitalizations or deaths from cardiac disease.^4^ However, these recommendations have not yet been universally adopted in clinical practice.^5^ The American Heart Association proposes combining risk equations with natriuretic peptides.^6^ One strategy pairs NT-proBNP testing with WATCH-DM, a score that estimates the risk of heart failure hospitalization in T2DM from routine clinical, laboratory, and electrocardiogram (ECG) measurements.^7,8^ Where a resting ECG has already been recorded, US standards of care for diabetes list an abnormal result among the reasons for further cardiac testing.^2^ If artificial intelligence (AI) applied to such an ECG can identify who is likely to have elevated NT-proBNP, it could help decide whom to test without a new examination or a blood sample.

AI applied to resting ECGs, alone or alongside other data, can estimate laboratory values, diagnoses, and future risk.^9–16^ ECG foundation models are neural networks pretrained once on hundreds of thousands to millions of recordings and offer general-purpose embeddings for new clinical questions.^17–19^ Models that estimate natriuretic peptide from ECGs have reported correlations of 0.57 to 0.85 with the measured value^9–11^ and, for elevated values, areas under the receiver operating characteristic curve (AUROCs) of 0.85 or more in external validation at cutoffs of 250 pg/mL or higher.^10,11^ A single-lead model trained on B-type natriuretic peptide has reached an AUROC of 0.85 for NT-proBNP ≥125 pg/mL in external validation.^20^ NT-proBNP depends on age, sex, and kidney function as well as on the heart,^21,22^ so part of the reported performance may reflect these factors. ECG models have also been compared with NT-proBNP for detecting asymptomatic left ventricular dysfunction, including among patients with T2DM.^23,24^ Other ECG models predict or detect heart failure^14–16,25^ or identify low ejection fraction, including in a randomized trial in primary care.^26–28^ To our knowledge, no ECG model of natriuretic peptide has been reported in diabetes or tested against a clinical model that includes kidney function and heart rate, with further adjustment for the age predicted by an ECG model, which can differ from a person’s actual age.

The Artificial Intelligence Ready and Exploratory Atlas for Diabetes Insights (AI-READI) study^29–31^ recruited adults at three sites in four strata ranging from normoglycemia to insulin-treated T2DM and collected ECGs along with cardiac, glycemic, and clinical values under a single protocol so that the ECGs can be compared with clinical measurements from the same visit.

Using AI-READI’s development participants, we compared nine publicly available ECG foundation models, each used with a linear head on its frozen embeddings (linear probing). Then we continued with xECG,^32^ one of the four that showed the strongest associations with NT-proBNP. With xECG, we built models that estimate NT-proBNP, troponin T (a marker of heart muscle injury), and hemoglobin A1c (HbA1c) from the ECG. HbA1c served as a glycemic comparison because heart rate, age, and body size differ between people with and without diabetes and could contribute to ECG models proposed for HbA1c^33^ and for prediabetes or diabetes.^34^

We first asked how well the NT-proBNP estimate, with no other input, identifies elevated values, and confirmed the findings in a held-out test set. We then asked whether the estimate reflects more than routine clinical measurements, heart rate, age, and known heart disease. We also asked whether the ECG provides as much information about HbA1c as it does about cardiac markers, and whether the foundation model’s information about NT-proBNP came from its pretraining or was available from simpler descriptions of the ECG. In T2DM, we compared the estimate with the WATCH-DM score. Finally, we applied the models unchanged to hospital patients in the Medical Information Mart for Intensive Care IV (MIMIC-IV)^35–39^ and to ECGs recorded months earlier. In patients with diabetes who underwent echocardiography, we asked whether the estimate corresponded to cardiac structure and function.

## Results

### The ECG estimate identifies elevated NT-proBNP in adults ranging from normoglycemia to insulin-treated type 2 diabetes

We studied 1,848 AI-READI participants in the development set and 339 in the test set (Fig. 1; Supplementary Table 1), of whom 18.2% and 18.9% had NT-proBNP ≥125 pg/mL, respectively. T2DM refers throughout to the two medication-treated strata. We estimated NT-proBNP from the ECG with a linear head fitted to the frozen xECG embeddings (Methods). We fitted the model to participants in all four strata rather than to those with T2DM alone, because NT-proBNP reflects the heart and not glycemia,^3^ because the full development set is more than twice the size of its T2DM part, and because the comparison with HbA1c needs the full glycemic range. In development, the model was fitted to participants from two sites and scored on the third (leave-one-site-out). The model fitted to all development participants was then applied to the test set without change. Values in parentheses after an estimate are 95% confidence intervals (CIs) unless another level is given.

**Fig. 1.**
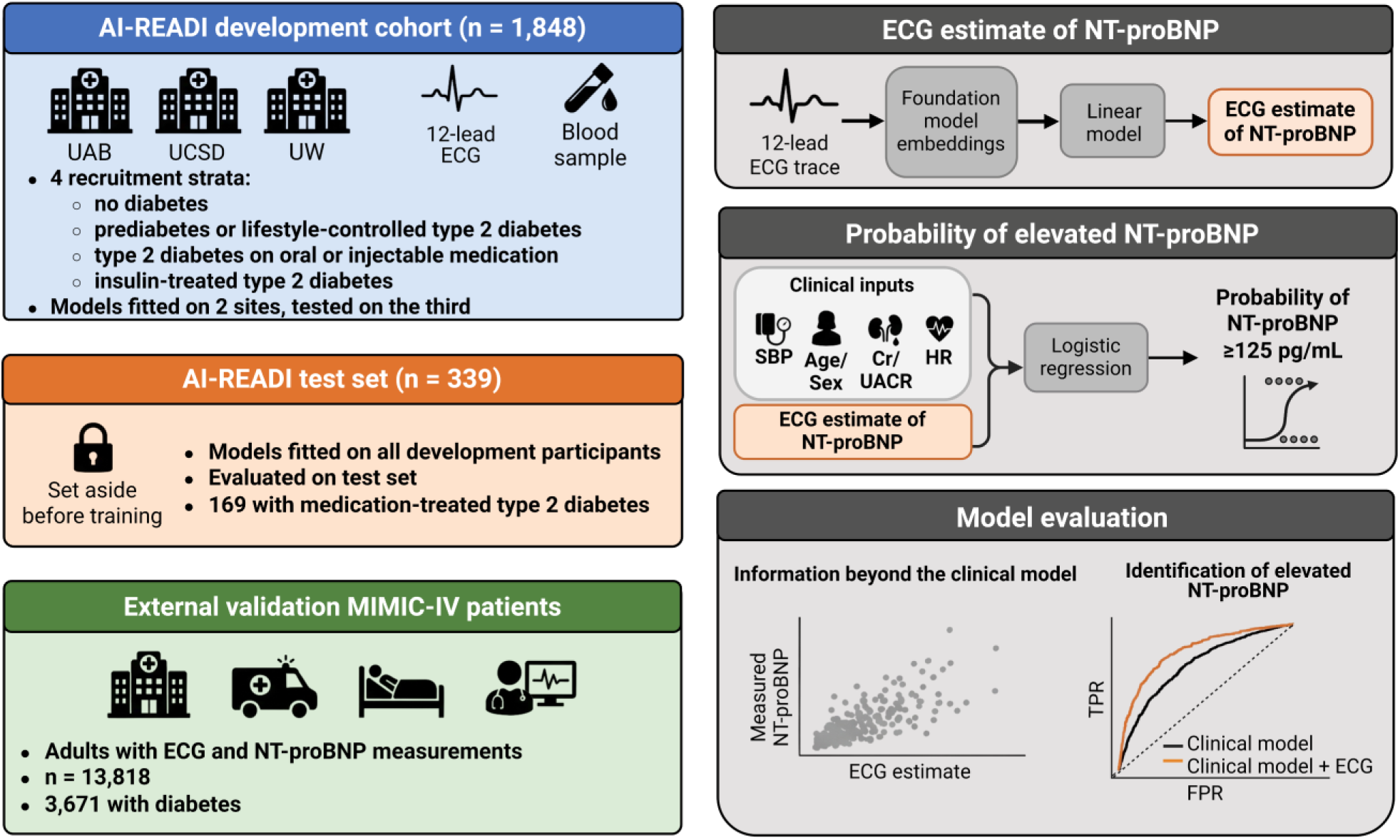
Study design. Models were fitted to AI-READI development participants and applied unchanged to the AI-READI test set and to MIMIC-IV hospital patients. The ECG traces, the scatter plot, and the curves are schematics, not study data. Cr indicates creatinine; ECG, electrocardiogram; FPR, false-positive rate; HR, heart rate; MIMIC-IV, Medical Information Mart for Intensive Care IV; NT-proBNP, N-terminal pro-B-type natriuretic peptide; SBP, systolic blood pressure; TPR, true-positive rate; UAB, University of Alabama at Birmingham; UACR, urine albumin-to-creatinine ratio; UCSD, University of California San Diego; and UW, University of Washington.

We first asked how strongly the ECG estimate, with no other input, is correlated with measured NT-proBNP. Its within-site Spearman correlation with NT-proBNP was 0.468 (0.430–0.502) in development participants and 0.481 (0.387–0.565) in the test set, where 155 participants (46%) were at the lower reporting limit of 36 pg/mL (Supplementary Fig. 1). Elevated NT-proBNP became more common as the ECG estimate rose (Fig. 2a). To express this ranking as the share of participants with elevated values, we grouped participants into quintiles of the estimate. In the test set, NT-proBNP ≥125 pg/mL was rare in the lowest quintile (2.9%) and present in half of the highest quintile (49.3%), compared with 18.9% of all participants. In development participants, the corresponding shares were 4.1% and 48.5%. The ECG estimate was therefore correlated with NT-proBNP to a similar degree in both sets, and elevated values were concentrated at its upper end.

**Fig. 2.**
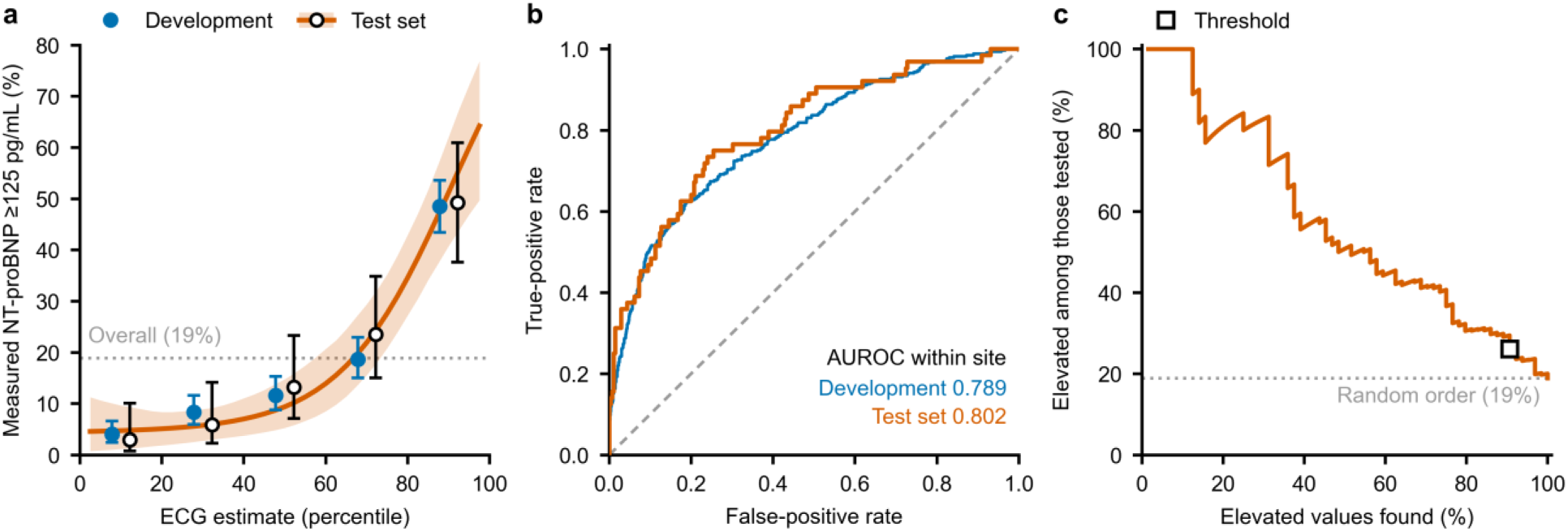
The ECG estimate identifies elevated NT-proBNP in adults ranging from normoglycemia to insulin-treated type 2 diabetes. AI-READI test-set participants (n = 339, 64 with NT-proBNP ≥125 pg/mL) and, in blue, development participants scored out of site (n = 1,848, 337 elevated). **a**, Percentage of participants with NT-proBNP ≥125 pg/mL by percentile of the ECG estimate. The curve is a logistic regression on a natural cubic spline of the test-set percentile (three degrees of freedom) with its 95% band, and the circles are quintiles with 95% intervals. **b**, Receiver operating characteristic curves pooled over the three sites for development (thin) and test-set participants. The AUROCs in the key are computed within each site. **c**, Precision-recall curve of the test set. The square marks the threshold set in development to find 90% of elevated values. In **a** and **c**, the dotted line marks the 19% of test-set participants with elevated values. AUROC indicates area under the receiver operating characteristic curve; ECG, electrocardiogram; and NT-proBNP, N-terminal pro-B-type natriuretic peptide.

The estimate identified NT-proBNP ≥125 pg/mL with an AUROC of 0.802 (0.734–0.864) in the test set and 0.789 (0.760–0.816) in development participants (Fig. 2b). With the threshold chosen in development as the highest value of the estimate that found 90% of elevated development values, the estimate would have found 90.6% (82.8–97.2%) of elevated test-set values (sensitivity) by testing 65.5% (60.2–70.5%) of participants, with a specificity of 40.4%. At this threshold, about a third of participants would not have been tested, and 94.9% of them had values below 125 pg/mL (negative predictive value). Of those tested, 26.1% had elevated values (positive predictive value), against 18.9% of all participants (Fig. 2c; Supplementary Table 2d). To check whether predicted risks matched observed risks, the estimate was converted to a probability by a logistic model fitted in development with the estimate as its only input. This probability was well calibrated in the test set, with a calibration intercept of 0.12 (−0.22 to 0.40) and a slope of 1.09 (0.80 to 1.47; Supplementary Table 2f). Decision curve analysis (Methods) weighed the tests avoided against the elevated values missed. Between threshold probabilities of 10% and 30%, the estimate had a higher net benefit than testing everyone or testing no one, whereas between 5% and 9% its net benefit was not clearly higher than that of testing everyone (Supplementary Fig. 2; Supplementary Table 2h). Because NT-proBNP varies by age, sex, and kidney function,^21,22^ we also asked whether the estimate identified elevated values within subgroups defined by site, age, estimated sex, body mass index (BMI), kidney function, and recruitment stratum. In development participants, AUROCs ranged from 0.745 to 0.840 across these subgroups, so discrimination was not confined to any one of them, whereas test-set subgroups were too small for precise estimates (Supplementary Table 2g; Supplementary Fig. 3). These results show that an ECG, without a blood or urine sample, ranks participants by their likelihood of elevated NT-proBNP.

### Clinical measurements and known heart disease explain only part of the ECG estimate’s association with NT-proBNP

An ECG-derived estimate of NT-proBNP could reflect characteristics already known to affect the peptide. As a check, we built a clinical model, a linear regression of log-transformed NT-proBNP on age, estimated sex, BMI, systolic blood pressure, creatinine, urine albumin-to-creatinine ratio, ECG heart rate, and recruitment stratum (Methods). This model was built for this study and, unlike the ECG estimate, needs blood and urine samples. Its prediction had a within-site Spearman correlation with measured NT-proBNP of 0.440 in development participants and 0.353 in the test set, below that of the ECG estimate by 0.028 (−0.016 to 0.075) and 0.128 (0.016–0.237). To measure how much of the ECG’s information the clinical model does not already have, we used a partial rank correlation adjusted for the clinical variables, site, stratum, and the clinical model’s prediction (Methods). The ECG estimate remained correlated with NT-proBNP after this adjustment, with a partial correlation of 0.307 (95% CI 0.261–0.351) in development participants (Supplementary Table 3) and 0.377 (0.263–0.477) in the test set (Supplementary Table 3d). To check that the result did not depend on the linear form of the clinical model, we replaced it with gradient-boosted trees, and the values were similar (Supplementary Table 3c,d). The ECG estimate thus carries information about NT-proBNP that the clinical measurements do not.

When the clinical model was refitted as a logistic model for NT-proBNP ≥125 pg/mL, adding the ECG estimate raised the test-set AUROC from 0.744 to 0.832 (difference 0.088; 0.054–0.127; Fig. 3a). To see how much each input contributed to the predictions of this model, we used Shapley additive explanations (SHAP) values.^40^ The ECG estimate contributed more than any other input, including creatinine and age, as could be expected for an input that was itself fitted to NT-proBNP (Fig. 3b; Supplementary Table 2i). The AUROC of the ECG estimate alone was 0.058 higher than that of the clinical model, with an interval that included zero (−0.015 to 0.135), and adding the clinical measurements to the estimate did not detectably raise its AUROC (Supplementary Table 2a). At thresholds set in development to find 90% of elevated values, however, adding them lowered the share of participants tested by 14.5 percentage points (9.7– 19.5) without a detectable drop in the share of elevated values found (Supplementary Table 2e; Supplementary Fig. 2; Supplementary Fig. 4). Adding the ECG estimate to the clinical model therefore improved discrimination, and adding the clinical measurements to the estimate reduced the number of tests needed.

**Fig. 3.**
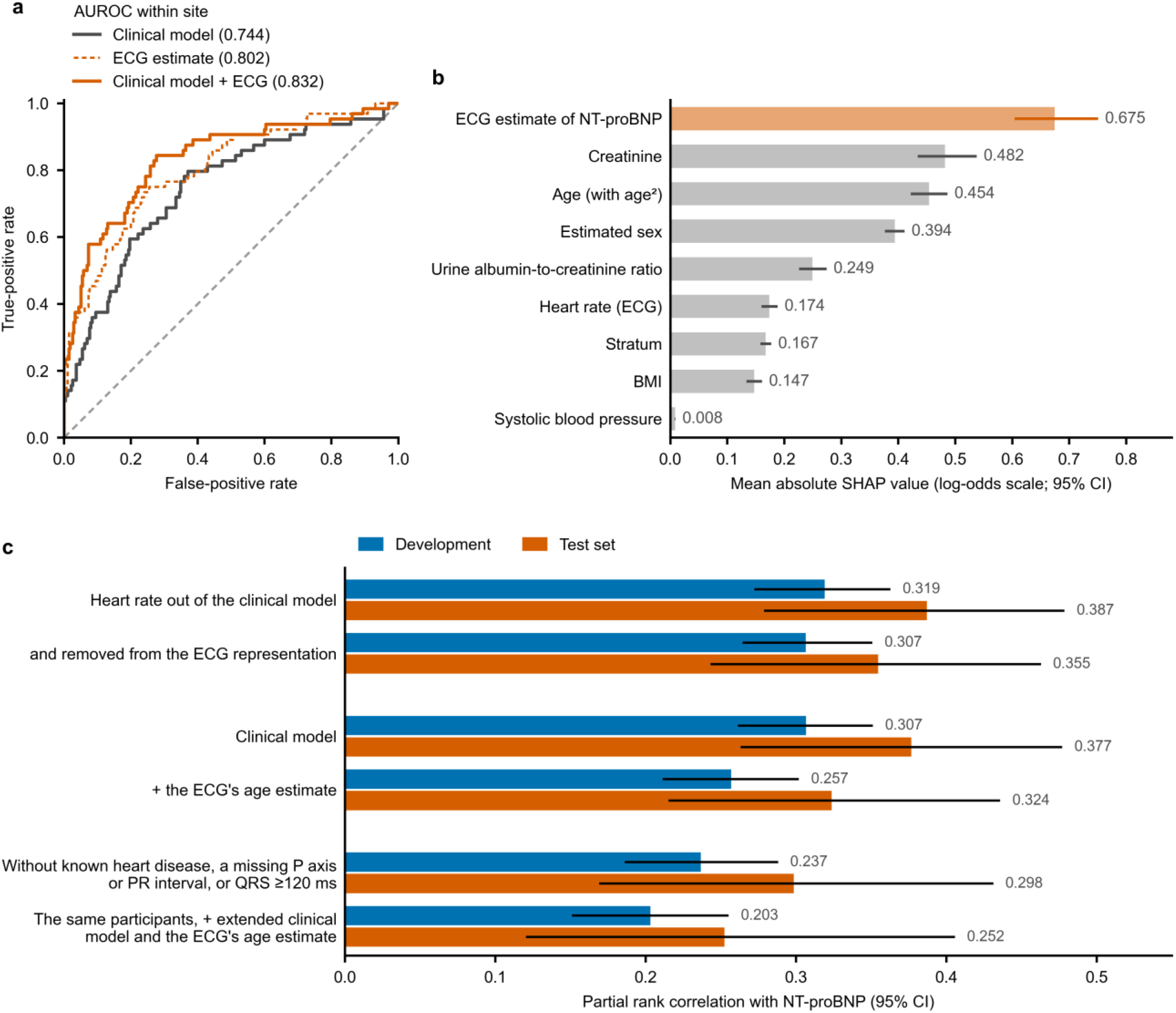
Clinical measurements and known heart disease explain only part of the ECG estimate’s association with NT-proBNP. **a**, Receiver operating characteristic curves for NT-proBNP ≥125 pg/mL in the 339 AI-READI test-set participants (64 elevated) for the clinical model without and with the ECG estimate and for the ECG estimate alone (short dashes). Curves pool the three sites, and the AUROCs in the key are computed within each site. **b**, Mean absolute SHAP value of each input of the clinical model with the ECG estimate in the same participants, with 95% intervals (Supplementary Table 2i). **c**, xECG partial rank correlation with NT-proBNP in development participants scored out of site and in test-set participants, with 95% intervals (Supplementary Tables 3d, 4a, 4d, and 4e). In the first two rows, heart rate is omitted from the adjustment and the clinical model. AUROC indicates area under the receiver operating characteristic curve; BMI, body mass index; ECG, electrocardiogram; NT-proBNP, N-terminal pro-B-type natriuretic peptide; and SHAP, Shapley additive explanations.

We then tested whether heart rate, the ECG’s own estimates of age and sex, kidney function, or known heart disease explained the association that remained after adjustment for the clinical model (Fig. 3c). Because NT-proBNP is associated with heart rate and the embeddings carry it, we removed heart rate from the embeddings, the clinical model, and the adjustment, which changed the correlation by less than 10% in both sets (Supplementary Table 4a). Because NT-proBNP rises with age and the ECG itself carries an estimate of age,^41^ we added the ECG’s age estimate to the adjustment, which reduced the development correlation by 16% (Supplementary Table 4e). Because NT-proBNP levels rise as kidney function declines, we also compared participants by kidney function. In development, the correlation was higher in participants with an estimated glomerular filtration rate below 60 mL/min/1.73 m²^42^ than in those with higher values, and the test-set subgroup below 60 was too small for a precise estimate (Supplementary Table 4b). Because the AI-READI release redacts sex and our estimate of it labels some men as female (Methods), we also added an ECG-derived sex estimate, which changed the correlation little. To see whether the estimate of sex itself affected the results, we also removed it from the clinical model and the adjustment, which changed the partial correlation by 0.011 (0.001–0.022) in development and 0.002 (−0.027 to 0.028) in the test set, and the test-set AUROC of the clinical model with the ECG estimate by −0.014 (−0.033 to 0.004; Supplementary Table 4c). To account for known heart disease, we excluded participants with self-reported heart disease, no measured P axis or PR interval, or QRS duration ≥120 ms and added to the adjustment the ECG’s age estimate and a clinical model extended with self-reported cardiovascular history, hemoglobin, and diabetes duration (Methods), which lowered the partial correlation to 0.203 (0.151–0.255) in development and 0.252 (0.120–0.406) in the test set (Supplementary Table 4d). The excluded participants accounted for 38 of the 64 elevated test-set values, and without them, the ECG estimate identified NT-proBNP ≥125 pg/mL with a test-set AUROC of 0.769 (0.655–0.871). Known heart disease and the ECG’s age estimate appear to explain only part of the association between the ECG estimate and NT-proBNP.

### The ECG is more strongly associated with cardiac markers than with glycemia

To test whether the ECG provides as much information about glycemia as about cardiac markers, we also estimated a second cardiac marker (troponin T) and a glycemic comparison (HbA1c), each using an ECG model and a clinical model, fitted as for NT-proBNP. After the same adjustment, the xECG prediction was also correlated with troponin T (partial correlation 0.229; 0.184–0.273), although less than with NT-proBNP (0.307). It was much less correlated with HbA1c (0.051; 0.003–0.095), which was 0.255 (0.193–0.320) below the value for NT-proBNP (Fig. 4a,b; Supplementary Table 3). To check that this ordering was not specific to xECG, we repeated the comparison with two simpler descriptions of the ECG, and the same ordering held (Fig. 4b). These were the eight automated measurements that the ECG machine reports with each recording and the median beat, which is the median of all beats in the recording sampled at 40 points in each of eight leads (Methods). In the test set, the troponin T model, applied the same way, gave 0.231 (0.114–0.334). Within glycemic and treatment groups, the ECG is therefore more strongly associated with NT-proBNP and troponin T than with HbA1c.

**Fig. 4.**
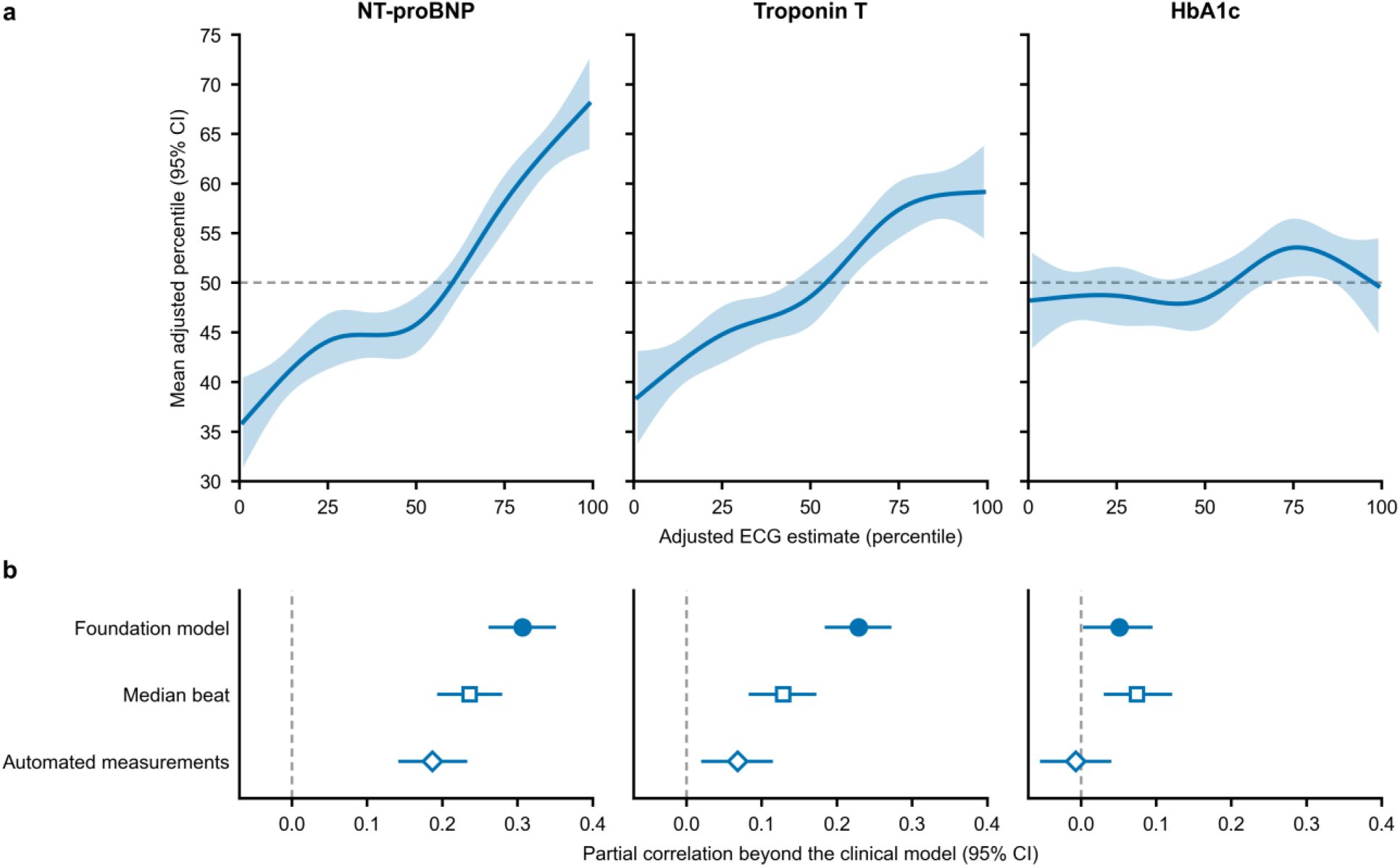
The ECG is more strongly associated with cardiac markers than with glycemia. **a**, In the 1,848 development participants (1,830 for HbA1c), the xECG out-of-site prediction and the measured target, each rank-transformed and adjusted for the clinical covariates and the clinical model’s prediction (Methods). Each curve is the mean percentile of the adjusted target across percentiles of the adjusted prediction, with its 95% band; the dashed line at 50 indicates no association after this adjustment. **b**, Partial correlation (95% CI) with each target for the foundation model (xECG; filled circles), the median beat (open squares), and the eight automated measurements (open diamonds), adjusted in the same way (Supplementary Table 3). The dashed line marks zero. ECG indicates electrocardiogram; HbA1c, hemoglobin A1c; and NT-proBNP, N-terminal pro-B-type natriuretic peptide.

### The foundation model outperforms simpler descriptions of the ECG

We next asked whether a foundation model was needed, or whether simpler descriptions of the ECG carry the same information. The partial correlation with NT-proBNP was 0.187 for the automated measurements, 0.236 for the median beat, and 0.307 for xECG (Fig. 5a; Supplementary Table 3), which was 0.070 above the median beat (95% CI 0.030–0.113). Fitted to the automated measurements and the median beat together, ridge regression gave 0.247 and gradient-boosted trees 0.237, and xECG was 0.060 (0.021–0.101) above the ridge model and 0.070 (0.032–0.112) above the trees (Fig. 5a; Supplementary Table 3). Given the same linear head, the eight other public foundation models gave between 0.169 and 0.332 in development (Methods; Supplementary Table 5; Supplementary Fig. 5). With one of these eight models (ECGFounder) in place of xECG, the partial correlation was 0.291 (0.176–0.398) in the test set and 0.475 (0.462–0.488) in MIMIC-IV. The strength of the association therefore depended on the pretrained model, but all nine detected it. To check whether pretraining, rather than the architecture, carried the information, we also used a randomly initialized encoder of the xECG architecture, which yielded 0.037 (−0.009 to 0.082; Fig. 5a) and was 0.270 (0.214–0.328) below the pretrained encoder. These results show that among development participants, the foundation model was more strongly associated with NT-proBNP than simpler ECG descriptions.

**Fig. 5.**
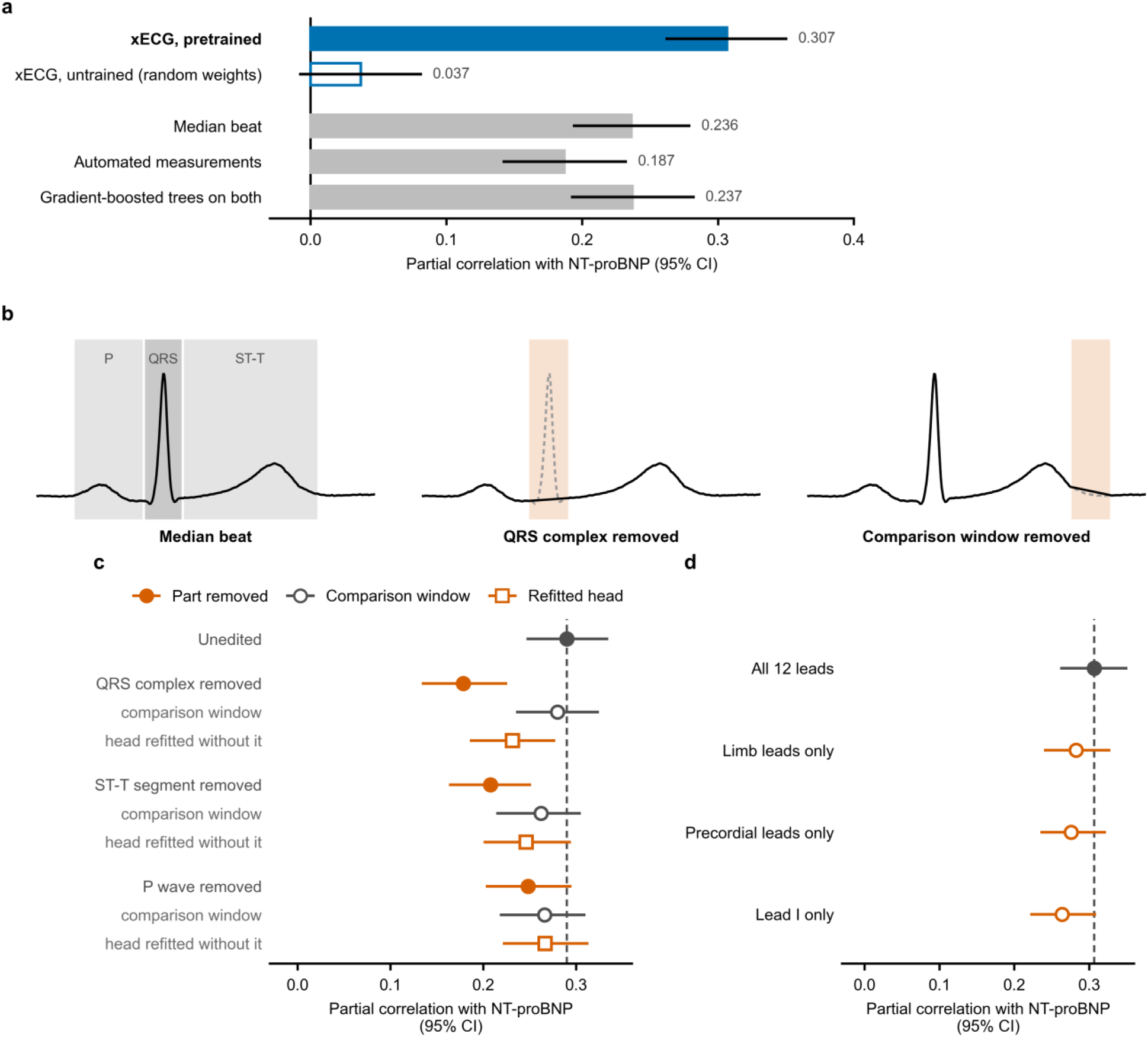
The foundation model outperforms simpler descriptions of the ECG. Partial rank correlation with NT-proBNP after adjustment for the clinical model in AI-READI development participants scored out of site, with 95% intervals. **a**, The pretrained xECG encoder, the same encoder with random weights, the median beat, the eight automated measurements, and gradient-boosted trees on the median beat and automated measurements together, in 1,848 participants (Supplementary Tables 3 and 5). **b**, The parts removed, drawn on a median lead II beat of AI-READI participants. In the middle and right beats, the shaded window is replaced by a straight line, and the dotted line is the unedited beat. **c**, The xECG correlation in 1,817 participants after one part of every beat was removed from all 12 leads (filled circles), after a comparison window was removed elsewhere in the beat (open circles; Methods), and with the head refitted to the edited recordings (squares). The dashed line marks the unedited value. **d**, The xECG correlation in 1,848 participants with all 12 leads or with only the limb leads, only the precordial leads, or only lead I, with the other leads set to zero. The dashed line marks the value with all 12 leads (Supplementary Table 5d). ECG indicates electrocardiogram, and NT-proBNP, N-terminal pro-B-type natriuretic peptide.

We then asked which parts of the ECG the estimate depends on, by removing one part of every beat from the recording and recomputing the estimate in 1,817 development participants (Fig. 5b–d). Removing the QRS complex reduced the partial correlation with NT-proBNP by 0.111 (0.069–0.156), compared with 0.010 when a comparison window of the same length was removed elsewhere in the beat, a difference of 0.101 (98.3% CI 0.047–0.156). Removing the ST-T segment reduced it by 0.082 (0.052–0.113), which was 0.054 (97.5% CI 0.012–0.093) more than removing a comparison window between QRS complexes, whereas the loss from removing the P wave (0.042; 0.017–0.068) was not established as more than the loss from its comparison window (difference 0.018; 97.5% CI −0.015 to 0.051). To see how much a single lead carries, we also used lead I alone, which gave 0.264 (0.221–0.309) against 0.307 for all 12 leads (Supplementary Table 5d). To see whether the rest of the recording could make up for a removed part, we refitted the linear head to the edited recordings. Refitting recovered part of each loss, with a correlation of 0.231 without the QRS complex, 0.246 without the ST-T segment, and 0.267 without the P wave, against 0.290 for unedited recordings in the same 1,817 participants (Fig. 5c). These removals indicate that the estimate draws on both the QRS complex and the ST-T segment, with the largest loss when the QRS complex was removed, and that the information is shared across leads.

### Adding the ECG estimate to WATCH-DM or to routine clinical measurements improves identification of elevated NT-proBNP in type 2 diabetes

We next compared the estimate with WATCH-DM, a score that predicts heart failure hospitalization in T2DM from clinical, laboratory, and ECG measurements.^8^ WATCH-DM was not designed to identify elevated NT-proBNP, but it has been proposed alongside NT-proBNP testing to screen for heart failure in T2DM, with NT-proBNP measured in those with a low score.^7^ Here we used the score only as a benchmark for choosing whom to test. Among the 169 test-set participants with T2DM, 37 of whom had NT-proBNP ≥125 pg/mL, the ECG estimate alone had an AUROC of 0.829, and WATCH-DM had an AUROC of 0.676 (Fig. 6a), a difference of 0.152 (0.016–0.280). In development participants with T2DM, the AUROCs were 0.807 and 0.768, and the interval for their difference included zero (Fig. 6b; Supplementary Table 6).

**Fig. 6.**
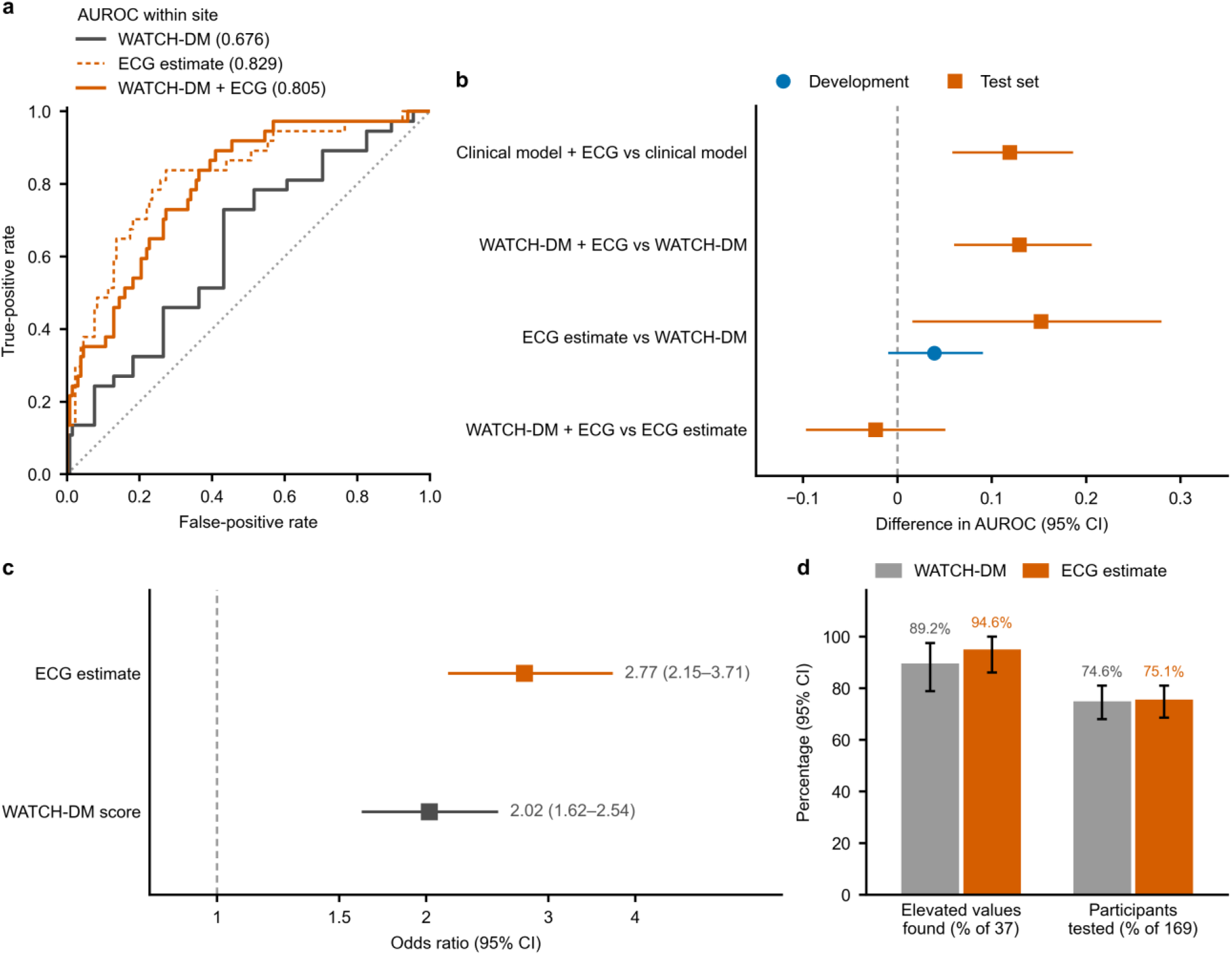
Adding the ECG estimate to WATCH-DM or to routine clinical measurements improves identification of elevated NT-proBNP in type 2 diabetes. The 169 AI-READI test-set participants with medication-treated T2DM (37 with NT-proBNP ≥125 pg/mL). The models with WATCH-DM or the clinical model were logistic models fitted to development participants with T2DM. In contrast, the ECG estimate alone was obtained from the model fitted to all development participants. **a**, Receiver operating characteristic curves pooled over the three sites for WATCH-DM without and with the ECG estimate and for the ECG estimate alone (short dashes). The AUROCs in the key are computed within each site. **b**, Difference in AUROC between two scores with 95% intervals (Supplementary Table 6). Squares are the test set, and the circle is the 726 development participants with T2DM scored out of site, for the one comparison that needs no model fitted in T2DM. The dashed line marks no difference. **c**, Odds ratio for NT-proBNP ≥125 pg/mL per SD of each input of the WATCH-DM + ECG model fitted to the 726 development participants with T2DM, with 95% intervals. One SD is a 1.7-fold higher ECG estimate or 3.7 WATCH-DM points. The dashed line marks an odds ratio of 1 (Supplementary Table 6). **d**, Percentage of elevated values found and of participants tested by each score at the threshold that found 90% of elevated values in development participants with T2DM, with 95% intervals. AUROC indicates area under the receiver operating characteristic curve; ECG, electrocardiogram; NT-proBNP, N-terminal pro-B-type natriuretic peptide; SD, standard deviation; and T2DM, type 2 diabetes mellitus.

Adding the estimate to WATCH-DM raised the test-set AUROC to 0.805, a gain of 0.129 (0.060–0.206), and in that model both the estimate and the WATCH-DM score were associated with elevated NT-proBNP (Fig. 6c; Supplementary Table 6). Adding the estimate to the clinical model also raised the AUROC, whereas adding WATCH-DM to the estimate gave no detectable gain (Fig. 6b). At thresholds chosen in development to find 90% of elevated values, the estimate and WATCH-DM did not differ detectably in the share of elevated test-set values found or in the share of participants tested (Fig. 6d). To check that participants with known heart disease did not drive this comparison, we repeated it without the 62 of the 169 who did not meet the cardiac history and ECG criteria (Methods), who had 24 of the 37 elevated values. In the other 107, 13 of whom had elevated values, the estimate again had the higher AUROC, although the interval for the difference included zero (Supplementary Table 6). To check whether a model fitted to T2DM alone would identify elevated values better in these participants, we fitted the same head only to the 726 development participants with T2DM, which gave a test-set AUROC of 0.819 against 0.829 for the model fitted to all participants (difference −0.009; −0.041 to 0.025; Supplementary Table 6). In T2DM, an ECG may therefore identify elevated NT-proBNP without the blood tests, blood pressure, BMI, and medical history that WATCH-DM also requires.

### The NT-proBNP estimate generalizes to hospital patients in MIMIC-IV and to ECGs recorded months earlier

To validate the model externally in another population and care setting, we applied the AI-READI model unchanged to 13,818 MIMIC-IV adults outside intensive care who had an ECG in sinus rhythm, without complete bundle-branch block or pacing, within 12 hours of an NT-proBNP measurement, 3,671 of them with diabetes (Supplementary Table 7a). Adjusted for the clinical variables available in MIMIC-IV (age, sex, creatinine, heart rate, care setting, and diabetes), the AI-READI estimate had a partial correlation with NT-proBNP of 0.515 (0.502– 0.528), and a similar one in patients with diabetes (Fig. 7a). Because NT-proBNP varies far more among hospital patients, 77.5% of whom had values of 125 pg/mL or more, we reweighted MIMIC-IV to the AI-READI distribution of NT-proBNP. The reweighted partial correlation was 0.281, compared with 0.307 in AI-READI development participants and 0.284 when the AI-READI value was recomputed with the MIMIC-IV adjustment variables and ECG exclusions (Fig. 7a; Supplementary Table 7c). Once the distribution of NT-proBNP was matched, the association in hospital patients was therefore close to that in AI-READI.

**Fig. 7.**
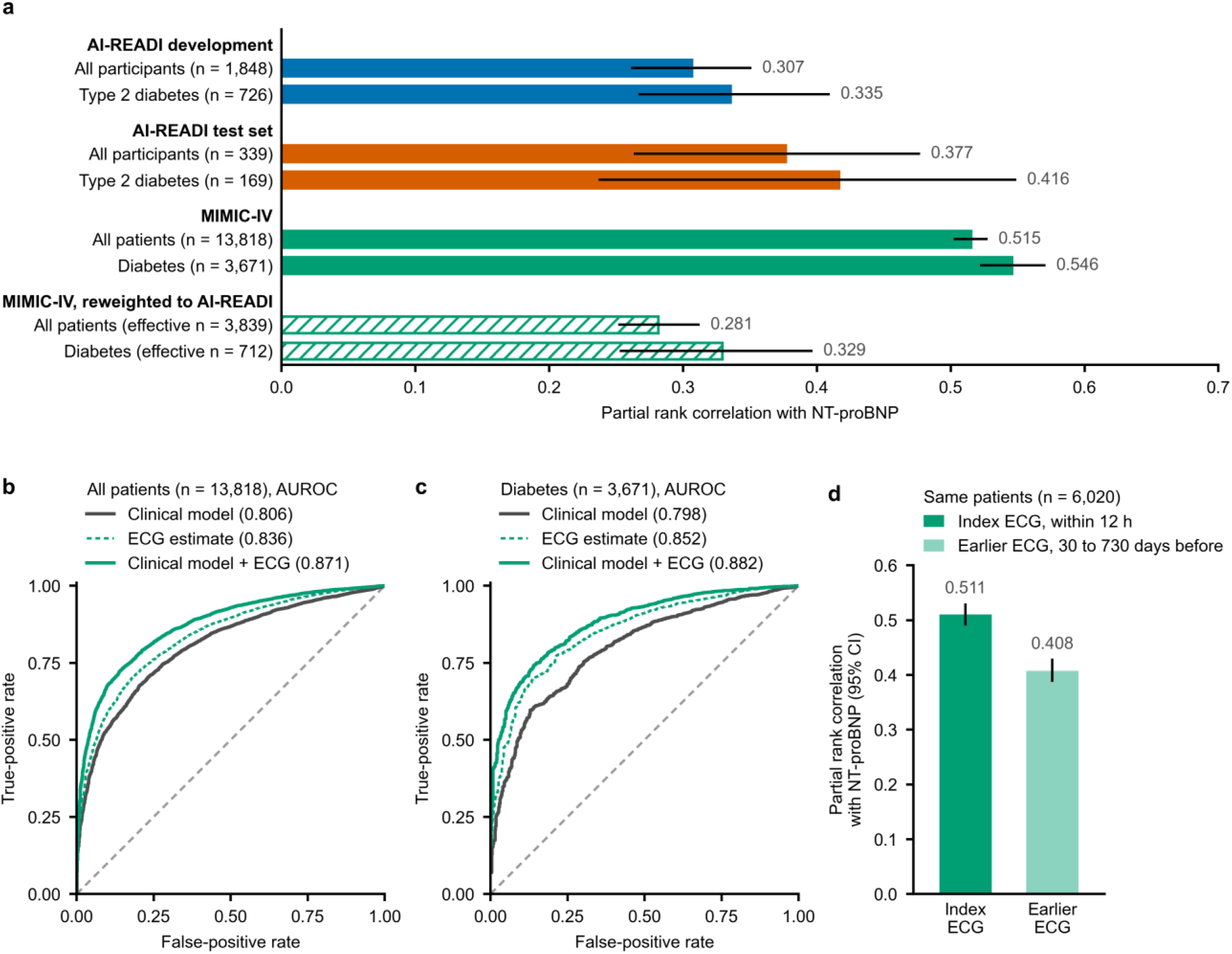
The NT-proBNP estimate generalizes to hospital patients in MIMIC-IV and to ECGs recorded months earlier. **a**, xECG partial rank correlation with NT-proBNP in AI-READI development participants scored out of site, in AI-READI test-set participants, and in MIMIC-IV with the AI-READI model applied unchanged. Within each cohort, the first bar represents all participants, and the second represents those with type 2 diabetes (AI-READI) or diabetes (MIMIC-IV); lines represent 95% intervals. Hatched bars are MIMIC-IV reweighted to the NT-proBNP distribution of the corresponding AI-READI development participants, with n the effective sample size and lines spanning the central 95% of the weighted draws (Supplementary Table 7c). **b**, Receiver operating characteristic curves for NT-proBNP ≥125 pg/mL in all MIMIC-IV patients for the clinical model without and with the AI-READI estimate, both refitted out of fold, and for the AI-READI estimate alone (short dashes). **c**, The same in patients with diabetes. **d**, Partial rank correlation with NT-proBNP of the AI-READI estimate from the index ECG and from an earlier ECG in the 6,020 patients with both, with 95% intervals. AUROC indicates area under the receiver operating characteristic curve; ECG, electrocardiogram; MIMIC-IV, Medical Information Mart for Intensive Care IV; and NT-proBNP, N-terminal pro-B-type natriuretic peptide.

The model’s ranking carried over, but its scale did not, because measured NT-proBNP was on average more than five times the estimate in MIMIC-IV but about equal to it in the AI-READI test set (Supplementary Fig. 1b; Supplementary Table 7b). The classification models were therefore refitted in MIMIC-IV, with each patient scored by a model fitted to other patients (out of fold).

Adding the AI-READI estimate to the refitted clinical model raised the AUROC for NT-proBNP ≥125 pg/mL by 0.065 (0.059–0.071; Fig. 7b). The AI-READI estimate used alone needed no refitting, because an AUROC depends only on the order of the scores, and had an AUROC of 0.836 (0.828–0.844), above that of the refitted clinical model, and a similar AUROC in patients with diabetes (Fig. 7c; Supplementary Table 7b). To check whether the AI-READI probabilities matched observed risks in hospital patients, we applied the AI-READI probability model unchanged. It predicted elevated values in 41.6% of patients on average against 77.5% observed (calibration intercept 2.15; 2.11 to 2.20), whereas a logistic model on the estimate refitted in MIMIC-IV out of fold had an intercept of 0.00 (−0.05 to 0.05) and a slope of 1.00 (0.96 to 1.04; Supplementary Table 7d). At the AI-READI threshold, the estimate found 96.8% of elevated values but required testing 92.0% of patients. At a threshold chosen in MIMIC-IV to find 90% of elevated values, its specificity was 49.0%, its positive predictive value 85.9%, and its negative predictive value 58.6% (Supplementary Table 7e), where the predictive values reflect the 77.5% of hospital patients with elevated NT-proBNP. Used alone, the AI-READI estimate therefore identified elevated NT-proBNP in hospital patients without refitting, although its probabilities and threshold needed recalibration.

Because NT-proBNP in hospital patients also reflects acute illness and known heart disease, and because AI-READI lacks recorded sex, race, and ethnicity, we also examined MIMIC-IV subgroups (Supplementary Table 7f). The AUROC of the estimate was 0.836 in the emergency department, 0.803 on the wards, and 0.860 in outpatients, and 0.864 in patients with and 0.819 in those without a prior diagnosis of heart failure. By recorded sex, it was 0.829 in women and 0.843 in men, but the partial correlation was lower in women (0.474; 0.455–0.493) than in men (0.558; 0.540–0.577). Across recorded race and ethnicity groups, the AUROC ranged from 0.830 to 0.845. Removing recorded sex from the clinical model and the adjustment changed the partial correlation by about 0.001. The estimate therefore identified elevated NT-proBNP in outpatients, in patients without known heart failure, and across recorded sex and race and ethnicity, although its association with NT-proBNP was weaker in women.

Because a previously recorded ECG may be months old, we also applied the AI-READI model to an earlier ECG recorded 30 to 730 days before the NT-proBNP measurement (median 138 days) in 6,020 MIMIC-IV patients. The earlier ECG yielded a partial correlation of 0.408 (0.387– 0.430), compared with 0.511 for the same patients’ index ECG (Fig. 7d), and increased the AUROC of the clinical model by 0.053 (0.045–0.062; Supplementary Table 7b). An ECG recorded months earlier thus still adds to the clinical model.

### The AI-READI estimate is associated with cardiac structure and function on echocardiography in hospital patients with diabetes

To interpret the AI-READI estimate, we asked whether it is associated with echocardiographic measures of cardiac structure and function, first in patients with diabetes. In MIMIC-IV-Echo,^43^ 1,536 MIMIC-IV patients with diabetes had an ejection fraction recorded on a transthoracic echocardiogram within 7 days of their ECG, and 465 (30%) had an ejection fraction below 50%. Beyond clinical risk factors and the eight automated ECG measurements, adding the ECG estimate raised the AUROC for an ejection fraction below 50% by 0.059 (95% CI 0.040–0.078; Fig. 8a), and with a higher estimate, the odds of a low ejection fraction were more than double (odds ratio per standard deviation 2.46; 2.07–2.92). The estimate was also associated with a greater left atrial dimension, with the ratio of early mitral inflow to early diastolic annular velocity (E/e′, a marker of left ventricular filling pressure), and with tricuspid regurgitation velocity (Fig. 8b). The results were similar in all 6,066 patients with a recorded ejection fraction, with or without diabetes, in whom the estimate was barely associated with aortic root diameter, which measures the aorta and not a chamber of the heart (Supplementary Table 8b). To ask whether the estimate is associated with the heart only through NT-proBNP, we added measured NT-proBNP to both models in all patients. This reduced the gain from the ECG estimate from 0.060 to 0.016 (0.012–0.020), whereas its associations with left atrial dimension and E/e′ were only partly reduced. Because NT-proBNP below 300 pg/mL is used to exclude acute heart failure (Methods), we also examined patients below that value, in whom the estimate still raised the AUROC for an ejection fraction below 50% when added to measured NT-proBNP. These results suggest that in hospital patients with diabetes, as in hospital patients overall, the ECG estimate is associated with an ejection fraction below 50%, a greater left atrial dimension, and a higher E/e′.

**Fig. 8.**
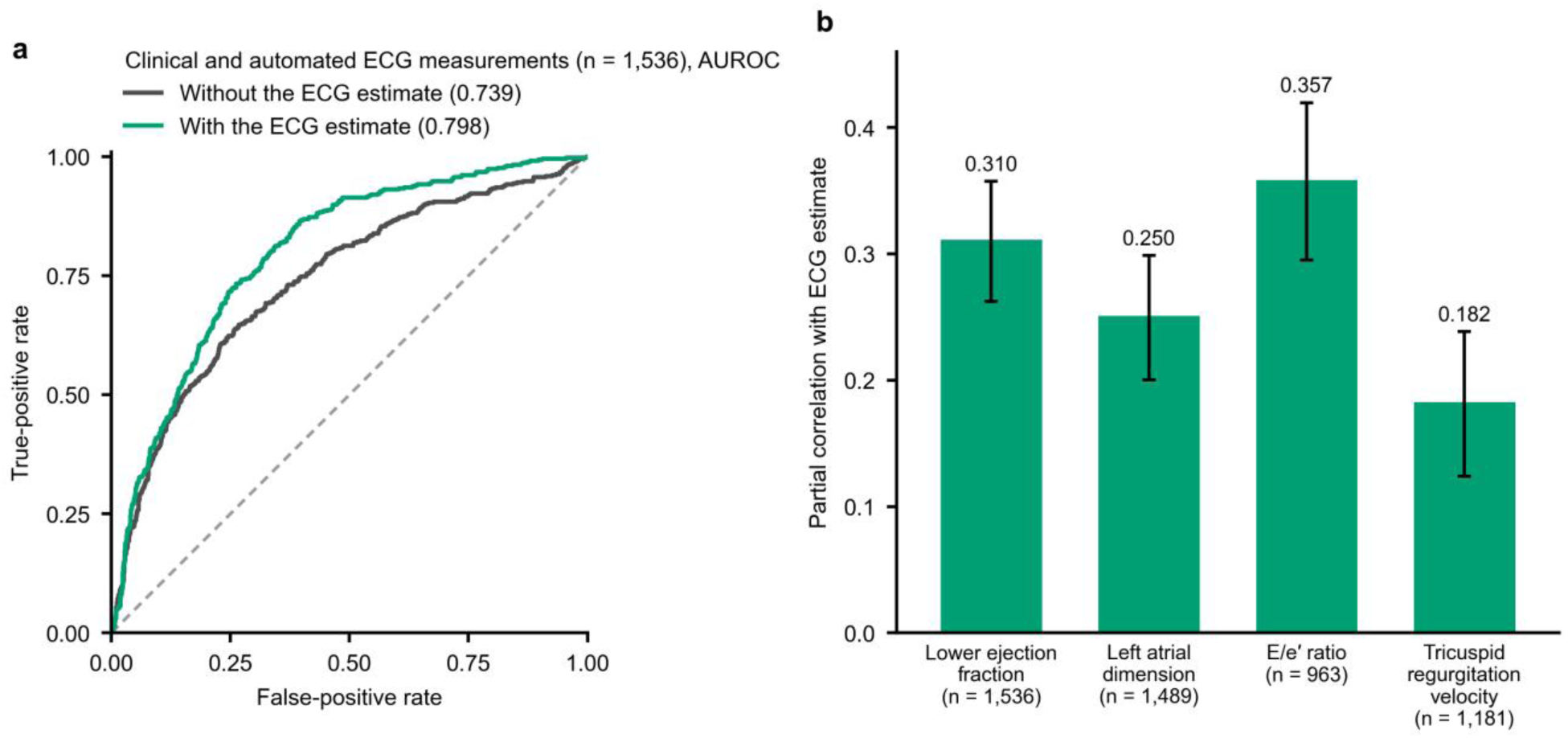
The AI-READI estimate is associated with cardiac structure and function on echocardiography in hospital patients with diabetes. MIMIC-IV patients with diabetes who had a transthoracic echocardiogram within 7 days of the ECG. **a**, Receiver operating characteristic curves for an ejection fraction below 50% in the 1,536 patients with a recorded ejection fraction (465 below 50%), for logistic models without and with the ECG estimate fitted out of fold (Methods). **b**, Partial rank correlation of the ECG estimate with each echocardiographic measure after adjustment for the covariates of these models, with 95% intervals (Supplementary Table 8b). Ejection fraction is sign-reversed so that a lower ejection fraction plots in the same direction as higher values of the other measures, and the number of patients with each measure is given under its bar. E/e′ is the ratio of early mitral inflow velocity to early diastolic mitral annular velocity. AUROC indicates area under the receiver operating characteristic curve; ECG, electrocardiogram; and MIMIC-IV, Medical Information Mart for Intensive Care IV.

## Discussion

In adults ranging from normoglycemia to insulin-treated T2DM, a public ECG foundation model identified elevated NT-proBNP levels from the ECG alone. The estimate added information to routine clinical measurements, such as kidney function and heart rate, and to WATCH-DM in T2DM. Beyond those measurements, the ECG provided more information about cardiac markers than about HbA1c, and its NT-proBNP information depended on pretraining. When applied unchanged to hospital patients, the estimate identified elevated NT-proBNP levels. In those with diabetes, it was associated with a lower ejection fraction, a greater left atrial dimension, and a higher E/e′. A previously recorded ECG could therefore help decide who should have an NT-proBNP test, without a new examination or a blood sample.

Current recommendations ask clinicians to consider NT-proBNP testing in adults with diabetes^1,2^ and to treat an abnormal resting ECG as an indication for further cardiac testing.^2^ An ECG-derived estimate of NT-proBNP would link these two recommendations rather than replace either. Where testing everyone is not done, it could help decide whom to test first, and where a previous ECG is available, it could add an estimate of NT-proBNP to the usual interpretation of the ECG without a new examination. An ECG model of diagnosed heart failure has been suggested for the same purpose, with a high score prompting NT-proBNP testing in primary care, although that use has not been evaluated.^25^ Our results suggest that an ECG estimate could set the order of testing rather than rule out an elevated value, because a threshold that found most elevated values still missed some. Its net benefit depended on how testing is weighed against missed elevated values, with no clear advantage over testing everyone where the aim is to miss as few as possible. The clinical model requires blood and urine samples, whereas WATCH-DM requires blood tests and a medical history. At the thresholds examined, neither found detectably more elevated values than the ECG estimate nor sent detectably fewer participants for testing. Where available, clinical measurements could make testing more selective, but we do not propose the clinical model with the ECG estimate as a tool, because it includes inputs specific to this study. Natriuretic peptide screening in T2DM has been assessed for cost-effectiveness,^44^ so an ECG-based ranking would need to be compared with testing everyone and with testing guided by a risk score.

Pretraining on large ECG collections appears to give the encoder information about the heart that the automated measurements and the median beat do not provide. However, models built on automated ECG measurements have been reported to detect low ejection fraction nearly as well as deep learning.^45^ Because all nine foundation models evaluated were associated with NT-proBNP, the association is unlikely to depend on any single model, and a frozen general-purpose encoder with a linear head fitted to fewer than 2,000 participants could detect elevated NT-proBNP. Models trained on larger hospital datasets have reported similar AUROCs on MIMIC-IV at the cutoff value used in this study, although they were evaluated on different patient subsets.^20,46^ Such an estimate can be built without training a new network, and here its ranking of patients carried over unchanged from AI-READI to hospital patients. Because the QRS complex and the ST-T segment represent ventricular depolarization and repolarization, the estimate appears to reflect ventricular activity. However, most of the association remained after either component was removed and the model refitted. A substantial association remained with lead I alone, as a natriuretic peptide model built for wearable single-lead ECGs has also shown,^20^ which could make the estimate usable for single-lead devices, although these were not tested here.

Models that estimate HbA1c from the ECG,^33^ or classify prediabetes or diabetes from it,^34^ have been reported, and AI applied to ECGs predicts prevalent and incident T2DM.^47^ Among our participants, most of the ECG information about HbA1c was shared with the clinical variables and the differences between the glycemic and treatment groups (Supplementary Table 3). ECG models of glycemia may therefore partly reflect characteristics that differ between people with and without diabetes, such as heart rate, age, and body size, although the ECG prediction of HbA1c remained slightly correlated with measured HbA1c after adjustment for the clinical model. In contrast, the ECG added considerably more information about NT-proBNP after adjustment for those characteristics.

Earlier ECG models of natriuretic peptides reported raw correlations with measured values,^9–11^ which are higher than our partial correlations but not comparable to them. A raw correlation includes what age, sex, and kidney function explain about NT-proBNP, whereas ours counts only what remains after a clinical model that includes those variables and the ECG’s heart rate. In one of these studies, a clinical model that included kidney function correlated with measured NT-proBNP about as closely as the ECG model did.^9^ Our results suggest that an ECG model of NT-proBNP detects information not available from routine clinical variables, although some of it reflects already recognized heart disease.

The ECG estimate was more strongly associated with NT-proBNP in MIMIC-IV than in AI-READI. This difference may partly reflect the wider range of NT-proBNP among hospital patients. When MIMIC-IV was reweighted to match the AI-READI distribution of NT-proBNP, the association became close to the AI-READI value. However, this matching does not show that range is the only reason. Because the model’s ranking carried over but its scale did not, and elevated values were far more common in MIMIC-IV, clinical use in a new setting would need local calibration, as a threshold fixed in one setting would not keep its meaning in another, and in hospital patients the AI-READI probabilities underestimated risk until they were recalibrated.

Because the data are cross-sectional, we cannot determine whether the ECG signal precedes an increase in NT-proBNP, although an ECG recorded months before the measurement was still associated with NT-proBNP. In MIMIC-IV, only ECGs in sinus rhythm without complete bundle-branch block or pacing were analyzed, most patients were tested in the emergency department for reasons that were not recorded, and echocardiograms were ordered for clinical reasons. Acute illness and reduced kidney function can raise NT-proBNP and alter the ECG simultaneously, which may have strengthened the association, although it remained in outpatients, in patients without known heart failure, and with ECGs recorded months earlier. The MIMIC-IV results therefore show that the ranking carries over to hospital patients but do not estimate screening performance. Most elevated test-set values were in participants excluded by our cardiac history and ECG criteria, so the results without them rest on few elevated values.

NT-proBNP itself has identified asymptomatic left ventricular dysfunction in T2DM little better than chance at this cutoff,^23^ and an ECG estimate shares this limitation. The participant-level AI-READI release did not include drug names, recorded sex, race, or ethnicity. In MIMIC-IV, the estimate identified elevated values in women and men and across recorded race and ethnicity groups, but its partial correlation was lower in women, as was its AUROC among AI-READI participants whose sex was estimated as female. The 125 pg/mL cutoff is the same for both sexes although NT-proBNP is higher in women,^21,48^ and sex-specific thresholds could be examined in the controlled-access AI-READI release. With three sites, we could not assess how the estimate would vary at a new site. WATCH-DM was computed using glucose that was not always fasting and without prior bypass surgery, and the interval for its difference from the ECG estimate included zero. Most intervals also do not account for variability in model fitting and threshold selection or for the choice of xECG among nine models.

A public ECG foundation model with a linear head fitted to a small cohort was sufficient to identify elevated NT-proBNP from the ECG, and the same approach could be tested for other markers that require a blood sample, as suggested by ECG models trained on laboratory panels.^13,46^ For NT-proBNP in diabetes, a prospective evaluation of ECG-assisted testing in adults with a resting ECG, using test results, echocardiography, and clinical outcomes as end points, would determine whether it improves on current practice.

## Methods

### Cohorts and ethics

AI-READI (release v3.0.0) is a cross-sectional cohort recruited between 19 July 2023 and 1 May 2025 at three United States academic centers (University of Alabama at Birmingham, University of California San Diego, and University of Washington) into four strata (no diabetes, prediabetes or lifestyle-controlled T2DM, T2DM on oral or non-insulin injectable medication, and insulin-treated T2DM). Participants were aged 40 years or older, and an ECG and blood and urine samples were collected at a single study visit.^30^ T2DM refers here to the two medication-treated strata, because the release does not separate lifestyle-controlled T2DM from prediabetes.^30,31^ The release’s recommended training and validation portions formed the development set, and its recommended test portion, balanced by stratum, formed the test set. According to the release documentation, the test portion had 88 participants in each of four self-reported race and ethnicity groups (Asian, Black, Hispanic or Latino, and White) and 176 of each sex, and the training and validation portions had 457 Asian, 431 Black, 292 Hispanic or Latino, and 748 White participants.^31^ Individual race, ethnicity, and sex are available only under controlled access and were not in the release we used. We included the 1,848 development-set and 339 test-set participants with ECG embeddings, automated measurements, NT-proBNP, troponin T, and all clinical covariates, of whom 726 and 169 had medication-treated T2DM (Supplementary Table 1; Supplementary Fig. 6).

AI-READI was approved by the institutional review board of the University of Washington (approval STUDY00016228), including reliance agreements with the boards of the other two sites, and all participants gave written informed consent.^30^ MIMIC-IV, MIMIC-IV-ECG, and MIMIC-IV-Echo are de-identified and available through PhysioNet, MIMIC-IV-ECG openly and the other two to credentialed researchers.^35–39,43^ The institutional review board of Beth Israel Deaconess Medical Center granted a waiver of informed consent for MIMIC-IV and approved its sharing.^35^ This secondary analysis used de-identified data under the AI-READI data use agreement and the PhysioNet credentialed data use agreement for MIMIC-IV and was not submitted for separate institutional review board review.

### Laboratory measurements

NT-proBNP (pg/mL), troponin T (ng/L), and HbA1c (%) came from the release’s clinical measurement table. Values at the lower reporting limits (36 pg/mL and 6 ng/L), 44% of development and 46% of test-set NT-proBNP values, were analyzed at those limits and therefore shared a single rank in the rank-based analyses. Models used natural logarithms of NT-proBNP, troponin T, and 1 + HbA1c. Thresholds were NT-proBNP ≥125 pg/mL^1^ and troponin T ≥14 ng/L.^7^

### ECG features and prediction models

Each ECG was represented by the 1,024-dimensional xECG embedding,^32^ by its median beat, and by its eight automated machine measurements (rate, PR, QRS duration, QT, QTc, and the P, QRS, and T axes), and for comparison by the embeddings of eight other public foundation models. The median beat is the point-by-point median of all beats in leads I, II, and V1–V6 from 250 ms before to 400 ms after each lead II R peak, with the baseline set to the first 50 ms, sampled at 40 points per lead (320 values). AI-READI ECGs were 11-s, 12-lead resting recordings at 500 Hz (Philips PageWriter TC30), and MIMIC-IV-ECG recordings were 10 s at 500 Hz. Every model received the central 10 s, prepared as described by its developers, except HuBERT-ECG, which received three 5-s windows spanning the recording (Supplementary Table 5). xECG is a recurrent network (xLSTM) pretrained without labels on the CODE, INCART, Chapman, and Ningbo collections and not on MIMIC-IV-ECG or AI-READI.^32^ It received the recording resampled to 100 Hz in millivolts without further standardization, its output was averaged over time, and we used the released weights (Hugging Face riccardolunelli/xECG_base_model_v1, revision b060532).

Unless stated otherwise, prediction models were ridge regression on standardized inputs, with missing values filled with training medians and the penalty chosen from 13 values between 10⁻¹ and 10⁵ by leave-one-out cross-validation within the training participants. For the foundation models, the encoder stayed frozen, and only the ridge head was fitted (linear probing). In development, each site was scored by models fitted to the other two (out-of-site), and models fitted to all development participants were applied unchanged to the test set. To check whether fitting to T2DM alone would help in T2DM, the xECG head was also fitted only to development participants with T2DM, scored out of site in development, and fitted to all of them for the test set. Without adjustment, we report the within-site Spearman correlation between each out-of-site prediction and the measured value, averaged over sites weighted by participants. The clinical model used the same ridge regression on age, age², estimated sex, BMI, systolic blood pressure, log creatinine (mg/dL), log(1 + urine albumin-to-creatinine ratio in mg/g), ECG heart rate, and stratum indicators, referred to throughout as the clinical covariates. Most of these inputs are routine measurements associated with natriuretic peptide concentration, which rises with age and is higher in women,^21,48^ is lower at higher BMI,^49,50^ rises as kidney function falls and with albuminuria,^21,22^ and is associated with heart rate.^21^ Systolic blood pressure was also included because it is an input of WATCH-DM.^8^ BMI, blood pressure, HbA1c, and the four measurements used to estimate sex were limited to the 0.5th and 99.5th percentiles among development participants, and blood pressure was the mean of the two measurements taken at the visit, or the single one available. The clinical model was built for this study as a check on the ECG estimate and is not an established clinical score. For classification, it was logistic regression on the same covariates, refitted in MIMIC-IV on the covariates available there. To choose the foundation model, we computed the partial correlation in development participants for each of the nine ECG foundation models with public pretrained weights evaluated on two published, peer-reviewed benchmarks that include NT-proBNP,^19,32^ each frozen with the same ridge head. The nine models were ST-MEM,^51^ ECG-JEPA,^52^ xECG,^32^ ECG-FM,^53^ ECGFounder,^17^ ECG-CPC,^19^ MERL,^54^ HuBERT-ECG,^18^ and ECGFM-KED.^55^ The partial correlations of the first four were the largest and did not differ detectably. Of these four, we chose xECG, the only one with code and weights under a permissive license and without MIMIC-IV-ECG in pretraining. To check the results with a second foundation model, ECGFounder was also applied to the test set and to MIMIC-IV with a head fitted in the same way. The window embeddings of HuBERT-ECG and ECG-CPC were averaged, and all embeddings were computed at full numerical precision.

Because the release redacts sex, we estimated it as the posterior probability of the taller component of a two-component Gaussian mixture on standardized height, hemoglobin, hematocrit, and log(1 + urine creatinine in mg/dL). The mixture was fitted to the 1,873 development participants with all four measurements, including 25 not analyzed because they lacked an ECG or another required measurement, and applied unchanged to the test set. Fitted the same way in NHANES III adults aged 40 or more,^56^ reweighted to the AI-READI distribution of sex, race and ethnicity, diabetes group, age, BMI, and albuminuria in 200 samples of 1,873, it identified recorded sex with an AUROC of 0.94 (Supplementary Table 4c). The release documents equal numbers of each sex in the test portion, whereas the estimate classified 39.5% of test-set participants as male.

### Partial correlation analyses

The ECG prediction and the measured target were each rank-transformed and residualized by least squares on a design, and the residuals were correlated by Spearman’s method. The design comprised the standardized clinical covariates, an indicator for each site × stratum cell, and the clinical model’s prediction entered as a cubic in its rank (scaled to (0, 1) and centered) to remove a curved relationship with the target. A positive value means the ECG prediction relates to the target in addition to the covariates and the clinical model’s prediction. For Fig. 4a, the percentile of the residualized target was regressed on a restricted cubic spline of the percentile of the residualized ECG prediction (knots at the 5th, 27.5th, 50th, 72.5th, and 95th percentiles), with a pointwise 95% band. Bootstrap draws refitted the design with the prediction models fixed. As a null check, targets were permuted 200 times within site × stratum in development, with every model refitted, and outcomes were permuted 200 times with the predictions fixed in the test set and in MIMIC-IV. As a second check, NT-proBNP was replaced 50 times by the out-of-site prediction of a gradient-boosted clinical model (scikit-learn default settings) plus its residuals permuted within site × stratum, and every model was refitted.

To remove heart rate, features whose absolute Spearman correlation with heart rate exceeded 0.5 in the training rows were dropped, a cubic in heart rate was regressed out of every remaining feature, and the model was refitted. We report the ratio of the correlations with and without removal. The ECG’s age estimate came from an xECG ridge model for chronological age, fitted in the same way and added to the design. Kidney subgroups used the CKD-EPI 2021 creatinine equation without race,^42^ with estimated sex (Supplementary Table 4b). Because the equation gives a man classified as female an estimated glomerular filtration rate that is up to about 25% lower, the subgroup below 60 mL/min/1.73 m² may include men with rates of 60 or more. Subgroups used the same predictions as the main analysis, with the design rebuilt within each subgroup and without stratum indicators within recruitment strata. An xECG ridge model for recorded sex, fitted to the MIMIC-IV patients, was applied unchanged to AI-READI, and its prediction was added to the design. In MIMIC-IV, recorded sex was replaced 50 times by a version with 12.5% of values switched (the estimated sex error rate in NHANES III). Separately, estimated sex in AI-READI and recorded sex in MIMIC-IV were removed from the clinical covariates, and the clinical model, the logistic models, and the design were refitted. For known heart disease, self-reported heart attack, other heart disease, and high blood pressure, together with hemoglobin and years since diabetes diagnosis, were added to the clinical model and the design (the extended clinical model), with years since diagnosis set to 0 outside T2DM and missing values filled and flagged. Separately, participants were retained only if they reported neither a heart attack nor other heart disease, had a measured P axis and PR interval (a proxy for sinus rhythm), and had a QRS duration below 120 ms.

To test whether the results depended on the linear form of the comparators, the clinical model, the clinical classifiers without and with the ECG estimate, and the models on the automated measurements and the median beat were also fitted as gradient-boosted trees (scikit-learn HistGradientBoosting, at least 20 participants per leaf, L2 penalty 1), with depth (2 or 3), learning rate (0.03 or 0.1), and number of trees (100 or 300) chosen by five-fold cross-validation within the training participants. The ECG estimate was not refitted. To test whether the information came from pretraining, the xECG architecture with random weights (fixed seed 20261150) and no pretrained checkpoint was given the same preprocessing and used in the same way as the pretrained encoder.

In the 1,817 development participants with an automated PR interval, QRS duration, and QT interval and at least three beats, we replaced the P wave, the QRS complex, or the ST-T segment of every beat in all 12 leads with the straight line joining its ends, locating each part from the lead II R peaks and the participant’s automated intervals, and recomputed the estimate with the heads fitted to unedited recordings. Each loss in the partial correlation was compared with the loss from removing a comparison window elsewhere in the beat. For the QRS complex, the window was the same segment moved by 20–80% of the RR interval. For the P wave and the ST-T segment, a moved window often fell on a QRS complex, yielding differences of −0.012 (98.3% CI −0.062 to 0.034) and −0.022 (−0.078 to 0.032), so a window of up to the same length was placed at random between QRS complexes instead. Intervals for these comparisons were widened using the Bonferroni method, accounting for the number of comparisons per window type: three with the moved window (98.3%) and two with the window between QRS complexes (97.5%). Each removal was also repeated with a refitted head. Leads were removed by setting them to zero and scored with the same heads. Because an edited recording differs from those used in pretraining, part of each loss may come from the edit itself.

### Classification

The ECG estimate alone was evaluated as a score for NT-proBNP ≥125 pg/mL, with the AUROC computed over case-control pairs within the same site. Where a probability was needed for calibration and net benefit, a logistic model with the estimate as its only input was fitted to development participants. A baseline model was fitted using logistic regression on age, age², and estimated sex, and a clinical model was fitted with and without the ECG estimate (clinical model and clinical model + ECG). Logistic models used standardized inputs and the default scikit-learn L2 penalty (C = 1), without class weighting or resampling, and were fitted to development participants using out-of-site ECG estimates and then applied to the test set. In T2DM, the models compared for discrimination and the WATCH-DM model used for net benefit were fitted to development participants with T2DM, whereas the ECG estimate and the other models used for calibration and net benefit were those fitted to all development participants. The calibration intercept was estimated using the logit of the predicted probability as an offset, and the slope by logistic regression on that logit. In development, we chose for each model the highest score that found at least 90% of elevated values, using the out-of-site ECG estimates and the in-sample probabilities of the logistic models, and applied it unchanged to the test set and its subgroups. In the test set, we also report average precision, calibration, the Brier score, and agreement with measured NT-proBNP on the log scale (Supplementary Table 2; Supplementary Fig. 1), and net benefit by decision curve analysis^57^ (Supplementary Fig. 2). We report net benefit at thresholds of 5% to 30%, which correspond to ordering up to 20 and about 3 tests to find one elevated value. The appropriate threshold depends on how the harm of an unnecessary test is weighed against that of a missed case.^57^

For the final logistic models, SHAP values^40^ divide each prediction among the inputs. For a logistic model on standardized inputs, with the inputs treated as independent, each input’s SHAP value is its coefficient times its distance from the development mean, on the log-odds scale. Age and age² were summed, as were the stratum indicators, and intervals for each input’s mean absolute value were computed from bootstrap draws of test-set participants. Each model treats the ECG estimate as a single input, so its SHAP value does not indicate which parts of the ECG the foundation model uses. In participants with T2DM, the integer WATCH-DM score,^8^ validated in several cohorts,^58^ was computed from the point table of its original report^8^ (age, BMI, systolic and diastolic blood pressure, glucose, HDL cholesterol, creatinine, QRS duration ≥120 ms, prior myocardial infarction, and prior coronary bypass surgery). Glucose was not necessarily fasting, and myocardial infarction was self-reported. Bypass surgery, which was not recorded, other missing items, and a diastolic blood pressure of exactly 80 mm Hg scored zero. The score was combined with the ECG estimate in a logistic model for NT-proBNP ≥125 pg/mL, fitted to development participants with T2DM, and we report the odds ratio for a 1-SD increase in each input.

### External validation in MIMIC-IV

We fitted the main models in AI-READI, the population of interest, and tested them unchanged in MIMIC-IV version 3.1 with MIMIC-IV-ECG version 1.0,^35–39^ which holds ECGs recorded between 2008 and 2019.^37^ We paired ECGs of adults recorded outside intensive care, in sinus rhythm at 20 to 250 beats per minute and without complete bundle-branch block or pacing on the machine statement, with an NT-proBNP measurement within 12 hours, kept the first pair per patient, and excluded ECGs that failed a waveform check or lacked a covariate (Supplementary Fig. 6). NT-proBNP values reported below the lower limit were set to half that limit, and values reported above the upper limit were not used. Diabetes of any type was defined by a diagnosis code from an admission discharged before the ECG, an earlier order for a non-insulin glucose-lowering drug other than a sodium-glucose cotransporter 2 inhibitor, or an earlier HbA1c ≥48 mmol/mol (6.5%). The care setting was the emergency department, a ward, or outpatient. In Supplementary Table 7, the estimated glomerular filtration rate uses the same CKD-EPI 2021 equation, and heart failure and atrial fibrillation are diagnosis codes for admissions discharged before the ECG. xECG embeddings were computed from the raw waveforms with the AI-READI code. The clinical model and the logistic models without and with the AI-READI estimate were refitted in MIMIC-IV out of fold over five patient folds, on age, age², recorded sex, log creatinine (nearest within 24 hours), ECG heart rate, and indicators of care setting × diabetes, which also formed the design of the partial correlation. To test whether the larger MIMIC-IV set would yield a better estimate, the same head was also fitted in MIMIC-IV on all patients and on those with diabetes and applied unchanged to AI-READI, and the all-patient head was scored out of fold in MIMIC-IV. As in AI-READI, we assessed the calibration of the AI-READI one-input probability model applied unchanged and of logistic models refitted out of fold, one of which had the AI-READI estimate as its only input. Testing decisions used the AI-READI development threshold of the estimate unchanged and, in each fold, the threshold that found 90% of elevated values in the other four folds. Subgroups were care setting, a diagnosis of heart failure on an admission discharged before the ECG, recorded sex, and recorded race and ethnicity, taken as the most frequent value over the patient’s admissions and grouped as White, Black, Hispanic or Latino, Asian, and other or unknown, with the design rebuilt within each subgroup.

To compare the two cohorts at the same NT-proBNP distribution, each MIMIC-IV patient was weighted by the ratio of the AI-READI to the MIMIC-IV share of their decile of AI-READI development NT-proBNP, after merging deciles that shared a boundary at the reporting limit or had fewer than 11 MIMIC-IV patients (seven groups). Each of the 2,000 weighted draws selected as many patients as the effective sample size, (Σw)²/Σw², with replacement and with probability proportional to weight. In each draw, the predictions and weights were held fixed, and the design was rebuilt. The estimate is the median over draws, and its interval is the central 95%, which describes MIMIC-IV standardized to the observed AI-READI distribution and is not a sampling interval for a hospital population. Differences from AI-READI pair each draw with a site-stratified AI-READI draw. Patients with diabetes were reweighted in the same way to AI-READI participants with T2DM (Supplementary Table 7). The AI-READI development value was also recomputed using the MIMIC-IV approach, with age, age², estimated sex, log creatinine, heart rate, and indicators of site × T2DM as adjustments, in participants with a measured P axis and PR interval and a QRS duration below 120 ms. For earlier ECGs, we applied the AI-READI model to each patient’s most recent other eligible ECG recorded 30–730 days before the NT-proBNP measurement, using the clinical covariates at the measurement and the heart rate from that ECG.

Echocardiographic measurements were obtained from MIMIC-IV-Echo (version 1.0.1),^43^ using the transthoracic echocardiogram nearest to the ECG, within 7 days before or after the ECG. An ejection fraction below 50% was analyzed as one group, because the heart failure classification considers 50% or more preserved and lower values mildly reduced or reduced.^59^ Logistic models for an ejection fraction below 50% on the clinical covariates, body surface area from the echocardiogram, and the eight automated ECG measurements, without and with the ECG estimate, were fitted out of fold over the same five patient folds (Supplementary Table 8). Partial rank correlations with left atrial dimension, E/e′, and tricuspid regurgitation velocity used the same covariates. One analysis was restricted to patients with NT-proBNP below 300 pg/mL, a cutoff reported to exclude acute heart failure in patients presenting with acute dyspnea,^60^ with the models that include measured NT-proBNP refitted in those patients.

### Statistics and reproducibility

Intervals are two-sided 95% percentile intervals from 2,000 bootstrap draws, stratified by site in AI-READI and drawn over patients in MIMIC-IV, except for the Wilson intervals of the group percentages in Fig. 2a and Supplementary Fig. 4 and of one share of 100% in Supplementary Table 6, the Wald intervals of the echocardiographic odds ratios, the standard-error bands of Fig. 4a, and the wider intervals of the contrasts between parts of the ECG, the only intervals adjusted for multiple comparisons. Differences between estimates and between AUROCs were computed on the same draws. Each analysis drew its own bootstrap samples, so where a supplementary table repeats a main estimate, it shows the main interval. In contrast, differences used the draws from their own analyses and were computed before rounding. The draws hold the fitted prediction models, the thresholds chosen during development, and the reweighting groups and weights fixed, so the intervals do not include the variability of fitting them, except that the model combining the estimate with WATCH-DM was refitted in each draw to obtain its odds ratios. In tables that describe participants or patients by characteristic, counts below 11, and counts from which they could be derived, are not shown. Analyses used fixed random seeds and Python 3.12 with scikit-learn 1.7.2, statsmodels 0.14.6, NumPy 2.3.5, SciPy 1.17.0, and PyTorch 2.10.0.

## Use of generative AI

Analysis code and manuscript editing were assisted by Claude (Anthropic). S.W. reviewed all code and analyses, and all authors reviewed the text and take responsibility for the content.

## Code availability

The fitted models (the linear head on xECG embeddings and the clinical models with and without its estimate), all fitted to the AI-READI development participants, are released with the code, together with the thresholds chosen in development. The weights of xECG^32^ and of the eight other foundation models are available from their developers (Supplementary Table 5). The analysis code and its tests are available at https://github.com/ScottWidmann/ecg-ntprobnp-diabetes.

## Data availability

This study analyzed AI-READI release v3.0.0 (https://doi.org/10.60775/fairhub.3),^31^ which has since been replaced by release v4.0.0 (https://doi.org/10.60775/fairhub.5). The current release is available to approved researchers under the AI-READI data use agreement. MIMIC-IV version 3.1 and MIMIC-IV-Echo version 1.0.1 are available to credentialed users through PhysioNet under its data use agreement,^36,43^ and MIMIC-IV-ECG version 1.0 is openly available through PhysioNet under the Open Data Commons Open Database License.^37^ NHANES III, used to validate estimated sex, is public. No participant-level data are redistributed.

## Acknowledgments

The research reported in this paper was supported by AIM-AHEAD Coordinating Center at the University of North Texas Health Science Center at Fort Worth. This research was, in part, funded by the National Institutes of Health (NIH) Agreement No. 1OT2OD032581. The views and conclusions contained in this document are those of the authors and should not be interpreted as representing the official policies, either expressed or implied, of the NIH. This project is supported by the National Institute on Minority Health and Health Disparities (NIMHD) of the National Institutes of Health (NIH) under award number 2 U54 MD007605. The content is solely the responsibility of the authors and does not necessarily represent the official views of the NIH. The funders played no role in study design, data collection, analysis and interpretation of data, or the writing of this manuscript. The AI-READI project is supported by NIH grant 1OT2OD032644 through the NIH Bridge2AI Common Fund program.

## Author contributions

S.W. conceived and designed the study, performed all analyses, and wrote the manuscript. K.I. provided resources, checked the analyses, contributed to the interpretation of the results, and reviewed and edited the manuscript. E.O. contributed to the conception and design of the study, supervised the study, acquired funding, and reviewed the manuscript. All authors approved the final manuscript and agree to be accountable for all aspects of the work.

