## Supplementary Files for "ECG foundation model embeddings identify elevated natriuretic peptide levels in type 2 diabetes"


### Supplementary Tables

#### Supplementary Table 1. Participants by group and recruitment stratum.

##### a. Characteristics by group and recruitment stratum.

| Characteristic | All | No diabetes | Prediabetes or lifestyle-controlled T2DM | T2DM, oral or injectable | T2DM, insulin |
| --- | --- | --- | --- | --- | --- |
| **Development participants** | | | | | |
| n | 1,848 | 666 | 456 | 568 | 158 |
| Age, y | 61 (52–69) | 60 (51–69) | 61 (51–69) | 62 (54–69) | 60 (52–70) |
| Estimated male, % | 35.0 | 34.7 | 30.9 | 38.2 | 36.7 |
| BMI, $kg/m^2$ | 28.2 (24.7–33.5) | 26.5 (23.4–30.9) | 27.6 (24.3–32.6) | 29.7 (25.9–35.0) | 32.5 (28.5–39.7) |
| SBP, mm Hg | 126 (116–138) | 126 (115–136) | 127 (116–138) | 128 (117–137) | 130 (118–139) |
| Creatinine, µmol/L | 73 (61–86) | 71 (61–83) | 70 (57–80) | 73 (63–89) | 85 (72–108) |
| UACR, mg/mmol | 0.8 (0.4–1.8) | 0.7 (0.3–1.3) | 0.7 (0.3–1.5) | 0.9 (0.4–2.3) | 1.7 (0.5–4.6) |
| ECG heart rate, bpm | 65 (58–73) | 63 (57–70) | 63 (57–70) | 68 (61–75) | 74 (66–80) |
| HbA1c, mmol/mol | 40 (37–45) | 37 (34–39) | 40 (38–42) | 45 (40–52) | 53 (45–63) |
| HbA1c, % | 5.8 (5.5–6.3) | 5.5 (5.3–5.7) | 5.8 (5.6–6.0) | 6.3 (5.8–6.9) | 7.0 (6.3–7.9) |
| NT-proBNP, pg/mL | 42 (36–94) | 52 (36–97) | 41 (36–82) | 37 (36–95) | 41 (36–123) |
| NT-proBNP ≥125 pg/mL, % | 18.2 | 17.9 | 13.8 | 20.6 | 24.1 |
| Troponin T, ng/L | 7.7 (6.0–11.9) | 7.0 (6.0–10.3) | 7.0 (6.0–10.0) | 8.9 (6.0–13.3) | 12.6 (7.2–22.9) |
| Troponin T | 18.7 | 13.1 | 13.2 | 22.4 | 44.9 |

| | | | | | |
|---|---|---|---|---|---|
| ≥14 ng/L, % | | | | | |
| **Test-set participants** | | | | | |
| n | 339 | 85 | 85 | 86 | 83 |
| Age, y | 61 (51–69) | 55 (47–66) | 60 (50–69) | 64 (55–71) | 64 (52–70) |
| Estimated male, % | 39.5 | 43.5 | 35.3 | 41.9 | 37.3 |
| BMI, $kg/m^2$ | 29.1 (25.7–33.5) | 28.0 (25.4–31.3) | 28.7 (25.3–32.5) | 30.3 (26.0–33.8) | 29.4 (26.8–36.8) |
| SBP, mm Hg | 126 (118–136) | 126 (120–136) | 125 (118–135) | 125 (117–132) | 127 (117–140) |
| Creatinine, µmol/L | 78 (63–94) | 73 (59–86) | 73 (62–88) | 80 (61–90) | 88 (70–126) |
| UACR, mg/mmol | 0.9 (0.4–2.3) | 0.7 (0.3–1.5) | 0.6 (0.3–2.0) | 0.9 (0.5–1.8) | 1.4 (0.6–5.2) |
| ECG heart rate, bpm | 66 (60–75) | 62 (57–69) | 62 (58–69) | 70 (64–77) | 72 (64–80) |
| HbA1c, mmol/mol | 42 (38–49) | 37 (33–39) | 40 (37–42) | 46 (42–52) | 52 (44–62) |
| HbA1c, % | 6.0 (5.6–6.6) | 5.5 (5.2–5.7) | 5.8 (5.5–6.0) | 6.4 (6.0–6.9) | 6.9 (6.2–7.8) |
| NT-proBNP, pg/mL | 42 (36–92) | 36 (36–69) | 36 (36–100) | 46 (36–79) | 61 (36–175) |
| NT-proBNP ≥125 pg/mL, % | 18.9 | 12.9 | 18.8 | 12.8 | 31.3 |
| Troponin T, ng/L | 9.2 (6.3–13.8) | 6.7 (6.0–9.9) | 8.3 (6.0–10.8) | 9.7 (6.3–13.6) | 14.4 (9.5–24.0) |
| Troponin T ≥14 ng/L, % | 24.5 | — | — | 22.1 | 53.0 |

Values are median (interquartile range) unless stated. A dash marks a share that corresponds to fewer than 11 participants, or one from which such a count could be derived.

**b. Participants by site and recruitment stratum.**

| Stratum | Development UAB | Development UCSD | Development UW | Test set UAB | Test set UCSD | Test set UW | Development, total | Test set, total |
|---|---|---|---|---|---|---|---|---|
| No diabetes | 211 | 176 | 279 | 21 | 17 | 47 | 666 | 85 |

| | | | | | | | | |
|---|---|---|---|---|---|---|---|---|
| Prediabetes or lifestyle-controlled T2DM | 124 | 162 | 170 | 22 | 26 | 37 | 456 | 85 |
| T2DM, oral or injectable | 232 | 170 | 166 | 35 | 30 | 21 | 568 | 86 |
| T2DM, insulin | 97 | 30 | 31 | 34 | 22 | 27 | 158 | 83 |
| All | 664 | 538 | 646 | 112 | 95 | 132 | 1,848 | 339 |

BMI, body mass index; ECG, electrocardiogram; HbA1c, hemoglobin A1c; NT-proBNP, N-terminal pro-B-type natriuretic peptide; SBP, systolic blood pressure; T2DM, type 2 diabetes mellitus; UAB, University of Alabama at Birmingham; UACR, urine albumin-to-creatinine ratio; UCSD, University of California San Diego; UW, University of Washington.

**Supplementary Table 2. Identification of NT-proBNP ≥125 pg/mL, agreement with measured NT-proBNP, and testing decisions.**

**a. Discrimination.**

| AUROC (95% CI) | Test set (n = 339, 64 elevated) |
|---|---|
| ECG estimate alone | 0.802 (0.734 to 0.864) |
| ECG estimate alone, development participants (n = 1,848) | 0.789 (0.760 to 0.816) |
| Age and sex | 0.635 (0.557 to 0.711) |
| Clinical model; clinical model + ECG | 0.744; 0.832 |
| Difference, ECG alone minus age and sex | 0.167 (0.094 to 0.243) |
| Difference, ECG alone minus clinical model | 0.058 (−0.015 to 0.135) |
| Difference, clinical model + ECG minus ECG alone | 0.030 (−0.023 to 0.087) |
| Difference, clinical model + ECG minus clinical model | 0.088 (0.054 to 0.127) |

**b. Average precision and Brier score.**

| Average precision and Brier score (95% CI) | Test set (n = 339, 64 elevated) |
|---|---|
| Average precision, ECG estimate alone (no-information value 0.189) | 0.578 (0.458 to 0.689) |
| Average precision, ECG estimate alone, development participants (n = 1,848; no-information value 0.182) | 0.524 (0.470 to 0.578) |

| | |
| --- | --- |
| Average precision, clinical model; clinical model + ECG | 0.469 (0.352 to 0.588); 0.638 (0.528 to 0.743) |
| Difference in average precision, clinical model + ECG minus clinical model | 0.169 (0.101 to 0.240) |
| Brier score, ECG estimate alone; clinical model; clinical model + ECG (0.153 with the prevalence as every probability) | 0.117 (0.093 to 0.141); 0.134 (0.111 to 0.159); 0.107 (0.085 to 0.131) |

**c. Agreement with measured NT-proBNP.**

| Agreement with measured NT-proBNP on the natural log scale (95% CI) | Test set (n = 339) |
| --- | --- |
| Pearson correlation | 0.527 (0.386 to 0.656) |
| $R^2$ | 0.273 (0.128 to 0.421) |
| Mean absolute error (a typical error of 1.69-fold) | 0.523 (0.465 to 0.588) |
| Spread of the estimates relative to the measured values | 0.57 times |

**d. Testing at the threshold chosen in development.**

| Threshold chosen in development (90% of elevated development values) | ECG estimate alone | Age and sex | Clinical model | Clinical model + ECG |
| --- | --- | --- | --- | --- |
| Share of elevated test-set values found (sensitivity) | 90.6% | 81.2% | 87.5% | 89.1% |
| Share of test-set participants tested | 65.5% | 71.4% | 63.4% | 51.0% |
| Specificity (share of participants without elevated values who were not tested) | 40.4% | 30.9% | 42.2% | 57.8% |
| Share of tested participants with elevated values (positive predictive value) | 26.1% | 21.5% | 26.0% | 32.9% |
| Share of untested participants with normal values (negative | 94.9% | 87.6% | 93.5% | 95.8% |

predictive value)

#### e. Differences in testing at that threshold.

| Difference (95% CI) | Elevated values found | Participants tested |
| --- | --- | --- |
| ECG alone minus clinical model | 3.1 points (−5.7 to 11.9) | 2.1 points (−3.5 to 8.0) |
| ECG alone minus age and sex | 9.4 points (−1.4 to 20.0) | −5.9 points (−11.5 to −0.3) |
| Clinical model + ECG minus ECG alone | −1.6 points (−8.3 to 5.5) | −14.5 points (−19.5 to −9.7) |
| Clinical model + ECG minus clinical model | 1.6 points (−5.3 to 8.9) | −12.4 points (−16.5 to −8.3) |

#### f. Calibration.

| Group | Calibration intercept, slope: ECG estimate alone | Calibration intercept, slope: clinical | Calibration intercept, slope: clinical + ECG |
| --- | --- | --- | --- |
| Whole test set | 0.12 (−0.22 to 0.40), 1.09 (0.80 to 1.47) | −0.04, 0.70 | −0.01, 0.89 |
| T2DM | 0.20 (−0.25 to 0.58), 1.08 (0.69 to 1.78) | −0.13, 0.65 | −0.11, 0.99 |

#### g. Subgroups.

| Subgroup | Development: n; elevated; AUROC (95% CI) | Test set: n; elevated; AUROC (95% CI) | Test set at the development threshold: found (95% CI); specificity; tested |
| --- | --- | --- | --- |
| Site, UAB | 664; 133; 0.792 (0.746 to 0.835) | 112; 20; 0.747 (0.617 to 0.864) | 90.0% (75.0 to 100.0); 31.5%; 72.3% |
| Site, UCSD | 538; 109; 0.765 (0.708 to 0.816) | 95; 21; 0.847 (0.734 to 0.940) | 90.5% (75.0 to 100.0); 43.2%; 64.2% |
| Site, UW | 646; 95; 0.805 (0.752 to 0.855) | 132; 23; 0.813 (0.707 to 0.904) | 91.3% (78.3 to 100.0); 45.9%; 60.6% |
| Age <65 years | 1,103; 100; 0.745 (0.691 to 0.800) | 204; 28; 0.752 (0.640 to 0.851) | 82.1% (66.7 to 95.5); 51.1%; 53.4% |
| Age ≥65 years | 745; 237; 0.748 (0.708 to 0.786) | 135; 36; 0.835 (0.751 to 0.909) | 97.2% (90.9 to 100.0); 21.2%; 83.7% |
| Estimated male | 647; 100; 0.840 (0.793 to 0.882) | 134; 21; 0.865 (0.747 to 0.958) | 95.2% (84.6 to 100.0); 46.9%; 59.7% |
| Estimated female | 1,201; 237; 0.761 (0.726 to 0.796) | 205; 43; 0.772 (0.687 to 0.851) | 88.4% (77.8 to 97.5); 35.8%; 69.3% |
| BMI <30 $kg/m^2$ | 1,103; 192; 0.796 | 195; 44; 0.818 (0.742 to | 90.9% (81.4 to 98.0); |

| | | | |
|---|---|---|---|
| | (0.757 to 0.832) | 0.883) | 44.4%; 63.6% |
| BMI ≥30 kg/m² | 745; 145; 0.780 (0.731 to 0.824) | 144; 20; 0.719 (0.568 to 0.874) | 90.0% (75.0 to 100.0); 35.5%; 68.1% |
| eGFR <60 mL/min/1.73 m² | 212; 104; 0.788 (0.718 to 0.850) | 56; 30; 0.788 (0.639 to 0.917) | 90.0% (79.2 to 100.0); 26.9%; 82.1% |
| eGFR ≥60 mL/min/1.73 m² | 1,636; 233; 0.775 (0.739 to 0.808) | 283; 34; 0.797 (0.696 to 0.878) | 91.2% (80.0 to 100.0); 41.8%; 62.2% |
| No diabetes | 666; 119; 0.783 (0.737 to 0.829) | 85; 11; 0.640 (0.421 to 0.877) | 81.8% (55.6 to 100.0); 45.9%; 57.6% |
| Prediabetes or lifestyle-controlled T2DM | 456; 63; 0.785 (0.723 to 0.842) | 85; 16; 0.819 (0.691 to 0.926) | 87.5% (68.4 to 100.0); 53.6%; 54.1% |
| T2DM, oral or injectable | 568; 117; 0.814 (0.766 to 0.860) | 86; 11; 0.835 (0.657 to 0.962) | 90.9% (66.7 to 100.0); 38.7%; 65.1% |
| T2DM, insulin | 158; 38; 0.802 (0.708 to 0.890) | 83; 26; 0.812 (0.669 to 0.929) | 96.2% (87.5 to 100.0); 19.3%; 85.5% |

Race and ethnicity were not in the participant-level release.

**h. Net benefit compared with testing everyone.**

| Threshold probability | Net benefit of the ECG estimate alone minus that of testing everyone (95% CI) |
|---|---|
| 10% | 0.024 (0.006 to 0.040) |
| 30% | 0.218 (0.171 to 0.263) |

The interval was above zero at every threshold between these two. From 5% to 9%, the interval of this difference included zero at four of the five thresholds (Supplementary Fig. 2).

**i. Mean absolute SHAP value of each input of the clinical model with the ECG estimate.**

| Input | Mean absolute SHAP value (95% CI) |
|---|---|
| ECG estimate | 0.675 (0.604 to 0.751) |
| Creatinine | 0.482 (0.434 to 0.538) |
| Age | 0.454 (0.422 to 0.486) |
| Estimated sex | 0.394 (0.376 to 0.411) |
| Urine albumin-to-creatinine ratio | 0.249 (0.226 to 0.274) |
| ECG heart rate | 0.174 (0.160 to 0.189) |
| Recruitment stratum | 0.167 (0.158 to 0.177) |
| BMI | 0.147 (0.134 to 0.161) |

| | | |
|---|---|---|
| Systolic blood pressure | | 0.008 (0.008 to 0.009) |

The 339 test-set participants, on the log-odds scale (Fig. 3b). Age includes $age^2$, and recruitment stratum sums the stratum indicators.

AUROC, area under the receiver operating characteristic curve; BMI, body mass index; ECG, electrocardiogram; eGFR, estimated glomerular filtration rate; NT-proBNP, N-terminal pro-B-type natriuretic peptide; SHAP, Shapley additive explanations; T2DM, type 2 diabetes mellitus; UAB, University of Alabama at Birmingham; UCSD, University of California San Diego; UW, University of Washington.

### Supplementary Table 3. Partial correlations of ECG predictions with three targets.

#### a. Partial correlations by ECG representation in development participants.

| ECG representation | NT-proBNP | Troponin T | HbA1c |
|---|---|---|---|
| xECG (1,024 dimensions) | 0.307 (0.261 to 0.351) | 0.229 (0.184 to 0.273) | 0.051 (0.003 to 0.095) |
| Median beat (320) | 0.236 (0.193 to 0.280) | 0.128 (0.083 to 0.173) | 0.074 (0.030 to 0.121) |
| Automated measurements (8) | 0.187 (0.141 to 0.233) | 0.068 (0.020 to 0.115) | −0.007 (−0.055 to 0.040) |
| xECG, type 2 diabetes only | 0.335 (0.267 to 0.410) | 0.213 (0.139 to 0.284) | 0.052 (−0.025 to 0.124) |
| xECG estimate without adjustment (within-site Spearman correlation) | 0.468 (0.430 to 0.502) | 0.523 (0.488 to 0.558) | 0.291 (0.249 to 0.333) |
| Shuffled outcomes, xECG: median (central 95%) | 0.001 (−0.051 to 0.056) | −0.004 (−0.064 to 0.055) | −0.002 (−0.040 to 0.045) |
| Target built from the clinical variables alone, xECG: median (central 95%) | 0.031 (−0.020 to 0.083) | — | — |
| n | 1,848 | 1,848 | 1,830 |

In type 2 diabetes, n = 726 (717 for HbA1c).

#### b. Differences between partial correlations.

| Difference between xECG partial correlations | Estimate (95% CI) | n |
|---|---|---|
| Troponin T minus NT-proBNP | −0.074 (−0.134 to −0.015) | 1,830 |
| HbA1c minus NT-proBNP | −0.255 (−0.320 to −0.193) | 1,830 |
| xECG minus automated measurements (NT-proBNP) | 0.120 (0.075 to 0.169) | 1,848 |

| | | |
|---|---|---|
| xECG minus median beat (NT-proBNP) | 0.070 (0.030 to 0.113) | 1,848 |
| xECG minus gradient-boosted trees on the automated measurements (NT-proBNP) | 0.140 (0.094 to 0.190) | 1,848 |
| xECG minus gradient-boosted trees on the median beat (NT-proBNP) | 0.074 (0.030 to 0.112) | 1,848 |
| xECG minus gradient-boosted trees on both together (NT-proBNP) | 0.070 (0.032 to 0.112) | 1,848 |
| xECG minus ridge regression on both together (NT-proBNP) | 0.060 (0.021 to 0.101) | 1,848 |

The troponin T and HbA1c differences were computed in the 1,830 participants with HbA1c.

#### c. Gradient-boosted comparators.

| Gradient-boosted comparators, NT-proBNP | Partial correlation (95% CI) | n |
|---|---|---|
| Gradient-boosted trees on the automated measurements | 0.166 (0.120 to 0.211) | 1,848 |
| Gradient-boosted trees on the median beat | 0.233 (0.191 to 0.278) | 1,848 |
| Gradient-boosted trees on both together | 0.237 (0.192 to 0.283) | 1,848 |
| Ridge regression on both together | 0.247 (0.202 to 0.292) | 1,848 |
| xECG, with a gradient-boosted clinical model in place of the linear one | 0.310 (0.263 to 0.354) | 1,848 |
| xECG, with both clinical models in the adjustment | 0.308 (0.262 to 0.349) | 1,848 |
| xECG, type 2 diabetes only, with a gradient-boosted clinical model | 0.350 (0.276 to 0.421) | 726 |

#### d. NT-proBNP and troponin T in the test set.

| Analysis | Estimate (95% CI) | n |
|---|---|---|
| **NT-proBNP** | | |
| All test-set participants | 0.377 (0.263 to 0.477) | 339 |
| Type 2 diabetes | 0.416 (0.237 to 0.549) | 169 |

| | | |
|---|---|---|
| Shuffled outcomes, median of 200 | −0.0003 | 339 |
| With the ECG's age estimate in the adjustment | 0.324 (0.215 to 0.436) | 339 |
| AUROC, NT-proBNP ≥125 pg/mL: clinical; clinical + ECG | 0.744; 0.832 | 339 (64 elevated) |
| AUROC difference | 0.088 (0.054 to 0.127) | 339 |
| With a gradient-boosted clinical model in place of the linear one | 0.370 (0.262 to 0.470) | 339 |
| Type 2 diabetes, with a gradient-boosted clinical model | 0.381 (0.212 to 0.531) | 169 |
| AUROC, NT-proBNP ≥125 pg/mL: gradient-boosted clinical classifier; with the ECG estimate | 0.757; 0.825 | 339 (64 elevated) |
| AUROC difference | 0.068 (0.030 to 0.110) | 339 |
| AUROC difference, ECG estimate alone minus gradient-boosted clinical classifier | 0.044 (−0.030 to 0.119) | 339 |
| **Troponin T** | | |
| All test-set participants | 0.231 (0.114 to 0.334) | 339 |

AUROC, area under the receiver operating characteristic curve; ECG, electrocardiogram; HbA1c, hemoglobin A1c; NT-proBNP, N-terminal pro-B-type natriuretic peptide.

**Supplementary Table 4. Checks of the xECG partial rank correlation with NT-proBNP.**

**a. Heart rate removed from the xECG embeddings.**

| Analysis | Estimate (95% CI) | n |
|---|---|---|
| Development: original representation | 0.319 (0.272 to 0.363) | 1,848 |
| Development: heart rate removed | 0.307 (0.264 to 0.351) | 1,848 |
| Development: share retained | 96.1% (92.5 to 99.4) | 1,848 |
| Development: share retained, heart rate in the adjustment | 101.1% (98.1 to 103.5) | 1,848 |
| Test set: original representation | 0.387 (0.279 to 0.479) | 339 |
| Test set: heart rate removed | 0.355 (0.243 to 0.463) | 339 |
| Test set: share retained | 91.6% (79.6 to 101.9) | 339 |

| | | |
|---|---|---|
| Test set: share retained, heart rate in the adjustment | 97.6% (85.8 to 106.6) | 339 |

xECG partial rank correlation with NT-proBNP, with ECG heart rate also left out of the clinical model and the design unless stated.

#### b. By kidney function.

| Stratum | Development (95% CI) | n | Test set (95% CI) | n |
|---|---|---|---|---|
| eGFR <60 mL/min/1.73 $m^2$ | 0.543 (0.403 to 0.643) | 212 | 0.365 (−0.005 to 0.736) | 56 |
| eGFR ≥60 mL/min/1.73 $m^2$ | 0.280 (0.233 to 0.328) | 1,636 | 0.336 (0.214 to 0.454) | 283 |

#### c. Estimated sex and the ECG-derived sex estimate.

| Analysis | Estimate (95% CI) | n |
|---|---|---|
| Estimated sex against recorded sex in NHANES III, AUROC: median (central 95%) of 200 samples | 0.936 (0.923 to 0.947) | — |
| Two-component mixture in the 1,873 development participants with all four inputs, of whom 1,848 were analyzed (Methods): improvement in the Bayesian information criterion over one component | 46.1 | 1,873 |
| Height difference between the two components, SD | 1.35 | 1,873 |
| Correlation of the mixture probability with height | 0.83 | 1,873 |
| ECG-derived sex estimate, out-of-fold AUROC for recorded sex in MIMIC-IV | 0.884 | — |
| ECG-derived sex estimate, AUROC against estimated sex in AI-READI | 0.799 | — |
| Development, NT-proBNP: without the ECG sex estimate | 0.307 (0.261 to 0.351) | 1,848 |
| Development, NT-proBNP: with it | 0.297 (0.252 to 0.342) | 1,848 |
| Test set, NT-proBNP: with the ECG sex estimate | 0.354 (0.252 to 0.458) | 339 |

| | | |
|---|---|---|
| MIMIC-IV, recorded sex 12.5% misclassified: change in the partial correlation with NT-proBNP, median (central 95%) of 50 draws | −0.001 (−0.001 to 0.000) | — |
| Development, NT-proBNP: estimated sex removed from the clinical model and the adjustment | 0.318 (0.275 to 0.364) | 1,848 |
| Development, difference, without minus with estimated sex | 0.011 (0.001 to 0.022) | 1,848 |
| Test set, NT-proBNP: estimated sex removed | 0.378 (0.272 to 0.474) | 339 |
| Test set, difference, without minus with estimated sex | 0.002 (−0.027 to 0.028) | 339 |
| Test-set AUROC without estimated sex: clinical model; clinical model + ECG | 0.733 (0.655 to 0.805); 0.818 (0.744 to 0.882) | 339 |
| Test-set AUROC difference, without minus with estimated sex: clinical model; clinical model + ECG | −0.010 (−0.034 to 0.010); −0.014 (−0.033 to 0.004) | 339 |
| MIMIC-IV, recorded sex removed from the clinical model and the adjustment: change in the partial correlation; in the AUROC of the clinical model + ECG | −0.001 (−0.002 to 0.000); −0.001 (−0.001 to 0.000) | 13,818 |

**d. Known heart disease accounted for.**

| Analysis | Estimate (95% CI) | n |
|---|---|---|
| **AI-READI development** | | |
| As in the paper | 0.307 (0.261 to 0.351) | 1,848 |
| Extended clinical model | 0.282 (0.235 to 0.326) | 1,848 |
| Without known heart disease, non-sinus proxy, or QRS ≥120 ms | 0.237 (0.186 to 0.288) | 1,461 |
| Both, with the ECG's age estimate | 0.203 (0.151 to 0.255) | 1,461 |
| **AI-READI test set** | | |
| As in the paper | 0.377 (0.263 to 0.477) | 339 |

| | | |
|---|---|---|
| Extended clinical model | 0.312 (0.191 to 0.425) | 339 |
| Without known heart disease, non-sinus proxy, or QRS ≥120 ms | 0.298 (0.169 to 0.431) | 244 |
| Both, with the ECG's age estimate | 0.252 (0.120 to 0.406) | 244 |

Development participants excluded were 294 with self-reported heart disease, 32 without a measured P axis or PR interval, and 142 with QRS ≥120 ms (criteria overlap). Of those excluded, 40.6% had NT-proBNP ≥125 pg/mL, compared with 12.3% of the others. In the test set, these were 79, <11, and 34, and 40.0% compared with 10.7%. In the excluded participants, the ECG estimate alone had an AUROC for NT-proBNP ≥125 pg/mL of 0.742 (0.689 to 0.791) in development and 0.764 (0.657 to 0.861) in the test set. A threshold chosen in the same way in the 1,461 development participants (180 elevated) found 92.3% (80.6 to 100.0) of the elevated values of the 244 test-set participants (26 elevated), while testing 71.3% (65.6 to 76.6).

**e. The ECG's age estimate added to the adjustment.**

| Analysis | Estimate (95% CI) | n |
|---|---|---|
| Development: as in the paper | 0.307 (0.261 to 0.351) | 1,848 |
| Development: with the ECG's age estimate | 0.257 (0.211 to 0.302) | 1,848 |
| Development: share retained | 83.8% (75.5 to 91.4) | 1,848 |
| Test set: as in the paper | 0.377 (0.263 to 0.477) | 339 |
| Test set: with the ECG's age estimate | 0.324 (0.215 to 0.436) | 339 |
| Test set: share retained | 85.9% (68.7 to 101.2) | 339 |

AUROC, area under the receiver operating characteristic curve; ECG, electrocardiogram; eGFR, estimated glomerular filtration rate; MIMIC-IV, Medical Information Mart for Intensive Care IV; NHANES III, Third National Health and Nutrition Examination Survey; NT-proBNP, N-terminal pro-B-type natriuretic peptide; SD, standard deviation.

**Supplementary Table 5. Nine ECG foundation models compared in AI-READI development participants.** Differences are each model minus xECG, and AUROC gains are for NT-proBNP ≥125 pg/mL when the ECG estimate is added to the clinical model.

**a. Partial correlation and AUROC gain.**

| Model | Partial correlation with NT-proBNP | Difference from xECG | AUROC gain |
|---|---|---|---|
| ST-MEM | 0.332 (0.289 to 0.375) | 0.025 (−0.008 to 0.056) | 0.050 (0.033 to 0.067) |
| ECG-JEPA | 0.313 (0.269 to 0.356) | 0.006 (−0.024 to 0.035) | 0.045 (0.030 to 0.061) |
| xECG | 0.307 (0.261 to 0.351) | — | 0.048 (0.032 to 0.065) |

| | | | |
|---|---|---|---|
| ECG-FM | 0.301 (0.260 to 0.346) | −0.006 (−0.043 to 0.029) | 0.037 (0.023 to 0.051) |
| ECGFounder | 0.245 (0.200 to 0.289) | −0.061 (−0.102 to −0.025) | 0.033 (0.021 to 0.045) |
| ECG-CPC | 0.226 (0.181 to 0.272) | −0.081 (−0.122 to −0.039) | 0.031 (0.018 to 0.043) |
| MERL | 0.209 (0.165 to 0.254) | −0.098 (−0.142 to −0.057) | 0.023 (0.011 to 0.035) |
| ECGFM-KED | 0.169 (0.123 to 0.215) | −0.138 (−0.183 to −0.096) | 0.026 (0.013 to 0.039) |
| HuBERT-ECG | 0.169 (0.125 to 0.214) | −0.138 (−0.181 to −0.093) | 0.023 (0.013 to 0.034) |

The paired differences among ST-MEM, ECG-JEPA, and ECG-FM were 0.019 (−0.013 to 0.047) for ST-MEM minus ECG-JEPA, 0.031 (−0.007 to 0.068) for ST-MEM minus ECG-FM, and 0.012 (−0.023 to 0.050) for ECG-JEPA minus ECG-FM.

**b. Pretraining data, license, and input.**

| Model | Pretraining data | MIMIC-IV-ECG in pretraining | License | Input given to the model | Embedding dimensions |
|---|---|---|---|---|---|
| ST-MEM | Chapman, Ningbo, CODE-15% | No | CC BY-NC 4.0 (code); none stated for the weights | 250 Hz; 12 leads; three 9-s crops; 0.67–40 Hz band-pass; standardized per crop | 768 |
| ECG-JEPA | Chapman, Ningbo, CODE-15% | No | MIT (code); none stated for the weights | 250 Hz; 8 leads (I, II, V1–V6); 10 s; millivolts | 768 |
| xECG | CODE, INCART, Chapman, Ningbo | No | MIT (code and weights) | 100 Hz; 12 leads; 10 s; millivolts | 1,024 |
| ECG-FM | MIMIC-IV-ECG, PhysioNet 2021 | Yes | MIT (code and weights) | 500 Hz; 12 leads; two 5-s segments; standardized per lead | 768 |
| ECGFounder | Harvard-Emory ECG Database | No | MIT (code and weights) | 500 Hz; 12 leads; 10 s; standardized over all leads | 1,024 |

| | | | | | |
|---|---|---|---|---|---|
| | | | | together | |
| ECG-CPC | Harvard-Emory ECG Database | No | CC BY 4.0 (weights) | 240 Hz; four 2.5-s windows | 512 |
| MERL | MIMIC-IV-ECG | Yes | MIT (code); none stated for the weights | 500 Hz; 12 leads; 10 s; scaled to 0–1 per recording | 512 |
| ECGFM-KED | MIMIC-IV-ECG | Yes | CC BY 4.0 (archive of code and weights) | 100 Hz; 12 leads; 10 s; millivolts | 768 |
| HuBERT-ECG | 11 data sets, one of them MIMIC-IV-ECG | Yes | CC BY-NC 4.0 (weights) | 100 Hz; 12 leads; three 5-s windows; 0.05–47 Hz band-pass; each lead scaled to −1 to 1 | 768 |

Licenses are those stated by the developers in November 2026. Where no license is stated for the weights, we used them for this comparison only and redistributed nothing.

**c. Partial rank correlation with NT-proBNP of the xECG architecture with random weights.**

| Analysis | Estimate (95% CI) | n |
|---|---|---|
| AI-READI development: random weights | 0.037 (−0.009 to 0.082) | 1,848 |
| AI-READI development: pretrained, same participants | 0.307 (0.261 to 0.351) | 1,848 |
| AI-READI development: pretrained minus random | 0.270 (0.214 to 0.328) | 1,848 |

**d. xECG partial rank correlation with NT-proBNP by the leads used.**

| Leads | Estimate (95% CI) | n |
|---|---|---|
| All 12 leads | 0.307 (0.261 to 0.351) | 1,848 |
| Limb leads only | 0.283 (0.240 to 0.328) | 1,848 |
| Precordial leads only | 0.276 (0.235 to 0.323) | 1,848 |
| Lead I only | 0.264 (0.221 to 0.309) | 1,848 |

AI-READI development participants scored out of site. The other leads were set to zero, and the head was the one fitted to all 12 leads (Fig. 5d).

AUROC, area under the receiver operating characteristic curve; CC BY, Creative Commons Attribution; CC BY-NC, Creative Commons Attribution-NonCommercial; ECG, electrocardiogram; MIMIC-IV, Medical Information Mart for Intensive Care IV; NT-proBNP, N-terminal pro-B-type natriuretic peptide.

**Supplementary Table 6. WATCH-DM and the ECG in T2DM, NT-proBNP ≥125 pg/mL.** The head fitted to T2DM alone was scored out of site in development and fitted to all 726 development participants with T2DM for the test set. The lower rows use the restriction of Supplementary Table 4d with the estimates and thresholds unchanged.

| Analysis | Development (n = 726) | Test set (n = 169) |
| --- | --- | --- |
| Elevated values | 155 | 37 |
| WATCH-DM, median (interquartile range) | 9 (6–11) | 9 (6–12) |
| AUROC, WATCH-DM | 0.768 (0.723 to 0.809) | 0.676 (0.569 to 0.774) |
| AUROC, WATCH-DM + ECG | — | 0.805 (0.716 to 0.880) |
| AUROC, clinical model; clinical model + ECG | — | 0.739 (0.640 to 0.834); 0.858 (0.784 to 0.922) |
| AUROC difference, WATCH-DM + ECG minus WATCH-DM | — | 0.129 (0.060 to 0.206) |
| Odds ratio for NT-proBNP ≥125 pg/mL per SD in the WATCH-DM + ECG model: ECG estimate; WATCH-DM score | 2.77 (2.15 to 3.71); 2.02 (1.62 to 2.54) | — |
| AUROC difference, clinical model + ECG minus clinical model | — | 0.119 (0.058 to 0.186) |
| AUROC, ECG estimate alone | 0.807 (0.764 to 0.849) | 0.829 (0.728 to 0.913) |
| AUROC, ECG estimate from a head fitted to T2DM alone | 0.800 (0.754 to 0.842) | 0.819 (0.727 to 0.902) |
| AUROC difference, head fitted to T2DM alone minus head fitted to all participants | −0.008 (−0.024 to 0.008) | −0.009 (−0.041 to 0.025) |
| Partial rank correlation with NT-proBNP, head fitted to all participants; to T2DM alone | 0.335; 0.315 | 0.416; 0.405 |
| Partial rank correlation difference, head fitted to T2DM alone minus head fitted to all participants | −0.020 (−0.050 to 0.010) | −0.012 (−0.105 to 0.057) |
| AUROC difference, ECG alone minus WATCH-DM | 0.039 (−0.010 to 0.091) | 0.152 (0.016 to 0.280) |

| | | |
| --- | --- | --- |
| AUROC difference, WATCH-DM + ECG minus ECG alone | — | −0.023 (−0.097 to 0.051) |
| AUROC, age and sex | — | 0.580 (0.468 to 0.693) |
| AUROC difference, ECG alone minus age and sex | — | 0.249 (0.136 to 0.364) |
| Threshold from development T2DM (90% found there), ECG alone: found; tested | — | 94.6% (86.1 to 100.0); 75.1% (68.6 to 81.1) |
| Threshold from development T2DM (90% found there), WATCH-DM: found; tested | — | 89.2% (78.9 to 97.6); 74.6% (68.0 to 81.1) |
| Difference, ECG alone minus WATCH-DM: found; tested | — | 5.4 points (−4.9 to 16.2); 0.6 points (−7.1 to 8.3) |
| Specificity at these thresholds, ECG alone; WATCH-DM | — | 30.3%; 29.5% |
| Elevated among tested, ECG alone; WATCH-DM | — | 27.6%; 26.2% |
| Normal among untested, ECG alone; WATCH-DM | — | 95.2%; 90.7% |
| Net benefit at threshold probabilities of 10%; 20%; 30%, ECG alone | — | 0.152; 0.108; 0.079 |
| Net benefit at the same thresholds, WATCH-DM (no interval computed for the difference) | — | 0.134; 0.075; 0.012 |
| **Without known heart disease, non-sinus proxy, or QRS ≥120 ms** | n = 525, 69 elevated | n = 107, 13 elevated |
| AUROC, ECG estimate alone | 0.769 (0.699 to 0.833) | 0.877 (0.747 to 0.970) |
| AUROC, WATCH-DM | 0.714 (0.639 to 0.780) | 0.659 (0.502 to 0.812) |
| AUROC difference, ECG alone minus WATCH-DM | 0.055 (−0.037 to 0.145) | 0.217 (−0.016 to 0.431) |
| ECG alone at the T2DM threshold: found; tested; specificity | — | 100.0% (Wilson 95% CI 77.2 to 100.0); 70.1% (61.7 to 78.5); 34.0% |
| WATCH-DM at the T2DM threshold: found; tested; specificity | — | 84.6% (60.0 to 100.0); 67.3% (58.9 to 75.7); 35.1% |
| **Removed by that restriction** | n = 201, 86 elevated | n = 62, 24 elevated |

| | | |
|---|---|---|
| AUROC, ECG estimate alone | 0.761 (0.689 to 0.825) | 0.754 (0.587 to 0.899) |
| AUROC, WATCH-DM | 0.708 (0.631 to 0.784) | 0.588 (0.431 to 0.746) |
| AUROC difference, ECG alone minus WATCH-DM | 0.054 (−0.031 to 0.141) | 0.166 (−0.040 to 0.375) |

AUROC, area under the receiver operating characteristic curve; ECG, electrocardiogram; NT-proBNP, N-terminal pro-B-type natriuretic peptide; SD, standard deviation; T2DM, type 2 diabetes mellitus.

**Supplementary Table 7. MIMIC-IV patients, the AI-READI model applied unchanged to MIMIC-IV, a MIMIC-IV model applied unchanged to AI-READI, and calibration, testing decisions, and subgroups in MIMIC-IV.**

**a. Patient characteristics.**

| Characteristic | All patients | Without diabetes | With diabetes | With diabetes and an echocardiogram within 7 days |
|---|---|---|---|---|
| n | 13,818 | 10,147 | 3,671 | 1,626 |
| Age, y | 68 (57–79) | 68 (55–80) | 70 (60–79) | 69 (60–79) |
| Male, % | 46.1 | 45.6 | 47.5 | 49.2 |
| BMI, $kg/m^2$ | 28.9 (24.6–34.4) | 28.2 (24.0–33.4) | 30.7 (26.2–36.6) | 30.4 (26.2–36.1) |
| BMI recorded, % | 71.3 | 68.6 | 78.8 | 79.7 |
| SBP, mm Hg | 129 (116–142) | 128 (115–140) | 130 (118–144) | 130 (118–145) |
| SBP recorded, % | 69.4 | 65.3 | 80.9 | 81.2 |
| Creatinine, µmol/L | 88 (71–124) | 88 (71–115) | 106 (80–150) | 106 (80–168) |
| eGFR <60 mL/min/1.73 $m^2$, % | 38.6 | 33.1 | 53.6 | 57.8 |
| ECG heart rate, bpm | 81 (69–96) | 82 (69–97) | 79 (68–93) | 82 (70–96) |
| NT-proBNP, pg/mL | 675 (148–2,885) | 582 (129–2,563) | 1,017 (222–3,910) | 1,990 (556–6,248) |
| NT-proBNP ≥125 pg/mL, % | 77.5 | 75.6 | 82.8 | 91.2 |
| Emergency department, % | 75.8 | 76.3 | 74.6 | 74.2 |
| Ward, % | 13.5 | 13.6 | 13.2 | 17.2 |
| Outpatient, % | 10.7 | 10.1 | 12.3 | 8.6 |

| | | | | |
| --- | --- | --- | --- | --- |
| Prior heart failure, % | 15.1 | 9.6 | 30.4 | 28.6 |
| Prior atrial fibrillation, % | 10.9 | 8.5 | 17.5 | 16.7 |

Values are median (interquartile range) unless stated. Sex is as recorded. BMI and SBP are the outpatient values closest to the ECG within 365 days, summarized for patients who had one. Heart failure and atrial fibrillation are ICD-10 I50 and I48, or ICD-9 428 and 427.31. ICD-10 I48 also includes atrial flutter, which ICD-9 codes separately as 427.32. A dash marks a share that corresponds to fewer than 11 patients, or one from which such a count could be derived.

**b. The AI-READI model applied unchanged to MIMIC-IV, and a MIMIC-IV model applied unchanged to AI-READI.**

| Analysis | Estimate (95% CI) | n |
| --- | --- | --- |
| **Index ECG, within 12 hours of the measurement** | | |
| All adults | 0.515 (0.502 to 0.528) | 13,818 |
| Diabetes | 0.546 (0.522 to 0.571) | 3,671 |
| Shuffled outcomes, median of 200 | 0.0001 | 13,818 |
| AUROC, NT-proBNP ≥125 pg/mL: refitted clinical model; + ECG; difference | 0.806; 0.871; 0.065 (0.059 to 0.071) | 13,818 |
| AUROC, ECG estimate alone (AI-READI model, unchanged) | 0.836 (0.828 to 0.844) | 13,818 |
| AUROC difference, ECG alone minus refitted clinical model | 0.030 (0.021 to 0.039) | 13,818 |
| AUROC, age and sex; difference, ECG alone minus age and sex | 0.743; 0.093 (0.083 to 0.103) | 13,818 |
| AUROC in diabetes, ECG alone; refitted clinical model; difference | 0.852 (0.836 to 0.866); 0.798; 0.054 (0.034 to 0.075) | 3,671 |
| AUROC in diabetes, refitted clinical model + ECG | 0.882 (0.869 to 0.895) | 3,671 |
| **Earlier ECG, 30–730 days before the measurement** | | |
| Partial correlation, earlier ECG | 0.408 (0.387 to 0.430) | 6,020 |
| Partial correlation, index ECG, same patients | 0.511 (0.490 to 0.531) | 6,020 |
| AUROC at 125 pg/mL, earlier | 0.797; 0.850; 0.053 (0.045 to | 6,020 |

| | | |
|---|---|---|
| ECG: clinical; + ECG; difference | 0.062) | |
| AUROC at 125 pg/mL, index ECG: clinical; + ECG; difference | 0.801; 0.868; 0.067 (0.059 to 0.076) | 6,020 |
| **Model trained on MIMIC-IV, applied unchanged to AI-READI** | | |
| MIMIC-IV, out-of-fold | 0.885 (0.878 to 0.890); 0.836; 0.049 (0.043 to 0.054) | 13,818 |
| MIMIC-IV with diabetes, out-of-fold | 0.893 (0.880 to 0.904); 0.852; 0.041 (0.029 to 0.052) | 3,671 |
| AI-READI development | 0.765 (0.737 to 0.793); 0.789; −0.023 (−0.046 to −0.0003) | 1,848 |
| AI-READI test | 0.835 (0.783 to 0.886); 0.802; 0.034 (−0.021 to 0.092) | 339 |
| AI-READI development, T2DM | 0.771 (0.728 to 0.814); 0.807; −0.036 (−0.073 to −0.001) | 726 |
| AI-READI test, T2DM | 0.869 (0.794 to 0.934); 0.829; 0.040 (−0.044 to 0.133) | 169 |
| Trained on MIMIC-IV patients with diabetes; difference in AI-READI development; test | −0.033 (−0.056 to −0.011); 0.006 (−0.052 to 0.066) | 1,848; 339 |

The earlier ECG was recorded a median of 138 days (interquartile range 64–305) before the NT-proBNP measurement. Measured NT-proBNP was, on average (geometric mean), 1.05 times the estimate in the AI-READI test set and 5.47 times in MIMIC-IV. In the rows for the model trained on MIMIC-IV, the AUROC values are those of the MIMIC-IV-trained model, the AI-READI-trained model, and their difference.

**c. xECG partial rank correlation unweighted and reweighted to the AI-READI NT-proBNP distribution.**

| Analysis | MIMIC-IV | AI-READI development |
|---|---|---|
| All participants, unweighted | 0.515 (0.502 to 0.528); n = 13,818 | 0.307 (0.261 to 0.351); n = 1,848 |
| All participants, MIMIC-IV reweighted to AI-READI | 0.281 (0.252 to 0.313); effective n = 3,839 | |
| Difference, reweighted MIMIC-IV minus AI-READI | −0.027 (−0.079 to 0.028) | |
| All participants, AI-READI with the MIMIC-IV adjustment variables and ECG exclusions | | 0.284 (0.235 to 0.328); n = 1,682 |
| Diabetes (MIMIC-IV) or T2DM | 0.546 (0.522 to 0.571); n = | 0.335 (0.267 to 0.410); n = 726 |

| | | |
|---|---|---|
| (AI-READI), unweighted | 3,671 | |
| Diabetes, MIMIC-IV reweighted to AI-READI T2DM | 0.329 (0.253 to 0.397); effective n = 712 | |
| Difference, reweighted MIMIC-IV minus AI-READI T2DM | −0.011 (−0.113 to 0.086) | |
| T2DM, AI-READI with the MIMIC-IV adjustment variables and ECG exclusions | | 0.298 (0.225 to 0.373); n = 641 |

**d. Calibration in MIMIC-IV.**

| Model | All patients (n = 13,818): intercept; slope; Brier score | Patients with diabetes (n = 3,671): intercept; slope; Brier score |
|---|---|---|
| AI-READI probability model, unchanged | 2.15 (2.11 to 2.20); 1.21 (1.17 to 1.27); 0.275 | 2.20 (2.11 to 2.29); 1.29 (1.19 to 1.40); 0.245 |
| ECG estimate alone, refitted out of fold | 0.00 (−0.05 to 0.05); 1.00 (0.96 to 1.04); 0.128 | 0.00 (−0.10 to 0.10); 1.06 (0.98 to 1.16); 0.106 |
| Clinical model, refitted out of fold | 0.00 (−0.04 to 0.05); 0.99 (0.95 to 1.04); 0.139 | 0.00 (−0.09 to 0.09); 1.03 (0.94 to 1.13); 0.119 |
| Clinical model + ECG, refitted out of fold | 0.00 (−0.05 to 0.05); 0.99 (0.96 to 1.03); 0.116 | 0.00 (−0.10 to 0.10); 1.07 (0.99 to 1.16); 0.096 |
| AI-READI probability model, unchanged: mean predicted probability; share with NT-proBNP ≥125 pg/mL | 41.6%; 77.5% | 48.2%; 82.8% |
| AI-READI probability model, unchanged: share elevated by fifth of predicted probability, lowest to highest (mean predicted) | 42.1% (9.7%); 67.7% (20.8%); 85.0% (36.2%); 94.3% (57.5%); 98.6% (83.7%) | — |
| ECG estimate alone, refitted out of fold: share elevated by fifth of predicted probability, lowest to highest (mean predicted) | 42.0% (41.8%); 67.7% (68.6%); 85.1% (84.6%); 94.5% (94.0%); 98.5% (98.7%) | — |

The AI-READI probability model is the logistic model with the ECG estimate as its only input, fitted to AI-READI development participants. Calibration intercepts use the logit of the predicted probability as an offset. Fifths are shown for all patients only, because in patients with diabetes the top fifth had fewer than 11 patients without elevated NT-proBNP, a count the other fifths would reveal.

**e. Testing decisions in MIMIC-IV.**

| Threshold and model | Sensitivity (95% CI) | Specificity | Positive predictive | Negative predictive | Share tested |
|---|---|---|---|---|---|

| | | | **value** | **value** | |
|---|---|---|---|---|---|
| **All patients (n = 13,818, 77.5% elevated)** | | | | | |
| AI-READI development threshold, unchanged: ECG estimate alone | 96.8% (96.4 to 97.1) | 24.6% (23.1 to 26.1) | 81.6% (80.9 to 82.2) | 68.9% (66.1 to 71.5) | 92.0% (91.5 to 92.4) |
| MIMIC-IV threshold (90% of elevated values found in the other folds): ECG estimate alone | 90.0% (89.4 to 90.5) | 49.0% (47.3 to 50.7) | 85.9% (85.2 to 86.5) | 58.6% (56.7 to 60.5) | 81.2% (80.6 to 81.8) |
| MIMIC-IV threshold: clinical model | 89.9% (89.3 to 90.5) | 41.4% (39.7 to 43.3) | 84.1% (83.5 to 84.8) | 54.3% (52.2 to 56.4) | 82.9% (82.3 to 83.5) |
| MIMIC-IV threshold: clinical model + ECG | 90.0% (89.4 to 90.5) | 58.7% (56.9 to 60.5) | 88.3% (87.6 to 88.9) | 62.9% (61.2 to 64.7) | 79.0% (78.3 to 79.7) |
| **Patients with diabetes (n = 3,671, 82.8% elevated)** | | | | | |
| AI-READI development threshold, unchanged: ECG estimate alone | 98.5% (98.0 to 98.9) | 17.3% (14.4 to 20.2) | 85.2% (84.0 to 86.3) | 70.3% (62.8 to 77.5) | 95.8% (95.1 to 96.4) |
| MIMIC-IV threshold (90% of elevated values found in the other folds): ECG estimate alone | 94.4% (93.6 to 95.2) | 39.3% (35.4 to 43.1) | 88.2% (87.1 to 89.3) | 59.2% (54.2 to 63.8) | 88.6% (87.6 to 89.6) |
| MIMIC-IV threshold: clinical model | 95.1% (94.3 to 95.8) | 24.1% (20.6 to 27.5) | 85.8% (84.6 to 87.0) | 50.3% (44.1 to 55.7) | 91.8% (90.8 to 92.6) |

| | | | | | |
|---|---|---|---|---|---|
| MIMIC-IV threshold: clinical model + ECG | 93.5% (92.6 to 94.4) | 49.8% (45.8 to 53.8) | 90.0% (88.9 to 91.1) | 61.4% (57.2 to 65.5) | 86.1% (84.9 to 87.1) |

Each MIMIC-IV threshold was chosen in four of the five patient folds and applied to the fifth. Predictive values depend on the share of patients with elevated NT-proBNP.

**f. Subgroups in MIMIC-IV.**

| Subgroup | n | NT-proBNP ≥125 pg/mL, % | AUROC, ECG estimate alone (95% CI) | AUROC, clinical model; clinical model + ECG | Partial rank correlation (95% CI) |
|---|---|---|---|---|---|
| **All patients** | | | | | |
| Care setting: Emergency department | 10,480 | 75.8 | 0.836 (0.827 to 0.844) | 0.799; 0.865 | 0.519 (0.504 to 0.534) |
| Care setting: Ward | 1,866 | 91.3 | 0.803 (0.767 to 0.836) | 0.807; 0.842 | 0.424 (0.385 to 0.461) |
| Care setting: Outpatient | 1,472 | 72.4 | 0.860 (0.841 to 0.880) | 0.760; 0.871 | 0.601 (0.565 to 0.633) |
| Prior heart failure: Yes | 2,093 | 94.3 | 0.864 (0.830 to 0.892) | 0.806; 0.889 | 0.444 (0.405 to 0.483) |
| Prior heart failure: No | 11,725 | 74.6 | 0.819 (0.812 to 0.828) | 0.794; 0.858 | 0.498 (0.483 to 0.513) |
| Recorded sex: Female | 7,444 | 77.5 | 0.829 (0.819 to 0.840) | 0.811; 0.867 | 0.474 (0.455 to 0.493) |
| Recorded sex: Male | 6,374 | 77.6 | 0.843 (0.832 to 0.853) | 0.799; 0.875 | 0.558 (0.540 to 0.577) |
| Recorded race and ethnicity: White | 8,846 | 82.6 | 0.834 (0.824 to 0.844) | 0.817; 0.874 | 0.499 (0.481 to 0.515) |
| Recorded race and ethnicity: Black | 2,657 | 69.6 | 0.830 (0.813 to 0.846) | 0.771; 0.858 | 0.540 (0.510 to 0.568) |
| Recorded race and ethnicity: Hispanic or Latino | 747 | 68.0 | 0.839 (0.807 to 0.869) | 0.761; 0.857 | 0.551 (0.492 to 0.601) |
| Recorded race and ethnicity: Asian | 416 | 76.2 | 0.845 (0.800 to 0.884) | 0.803; 0.885 | 0.547 (0.462 to 0.617) |

| | | | | | |
|---|---|---|---|---|---|
| Recorded race and ethnicity: Other or unknown | 1,152 | 63.5 | 0.840 (0.818 to 0.863) | 0.805; 0.874 | 0.550 (0.503 to 0.591) |
| **Patients with diabetes** | | | | | |
| Care setting: Emergency department | 2,738 | 82.2 | 0.854 (0.837 to 0.871) | 0.793; 0.880 | 0.550 (0.521 to 0.577) |
| Care setting: Ward | 483 | 91.7 | 0.826 (0.766 to 0.880) | 0.863; 0.882 | 0.495 (0.423 to 0.564) |
| Care setting: Outpatient | 450 | 76.7 | 0.861 (0.822 to 0.895) | 0.735; 0.864 | 0.576 (0.502 to 0.640) |
| Prior heart failure: Yes | 1,116 | 94.9 | 0.851 (0.801 to 0.894) | 0.794; 0.881 | 0.449 (0.397 to 0.499) |
| Prior heart failure: No | 2,555 | 77.5 | 0.826 (0.809 to 0.845) | 0.776; 0.861 | 0.534 (0.503 to 0.563) |
| Recorded sex: Female | 1,928 | 81.2 | 0.844 (0.823 to 0.866) | 0.797; 0.877 | 0.532 (0.498 to 0.565) |
| Recorded sex: Male | 1,743 | 84.6 | 0.862 (0.839 to 0.882) | 0.801; 0.890 | 0.560 (0.525 to 0.594) |
| Recorded race and ethnicity: White | 2,120 | 87.2 | 0.861 (0.840 to 0.880) | 0.819; 0.894 | 0.540 (0.507 to 0.570) |
| Recorded race and ethnicity: Black | 959 | 76.3 | 0.821 (0.789 to 0.852) | 0.773; 0.853 | 0.512 (0.456 to 0.557) |
| Recorded race and ethnicity: Hispanic or Latino | 285 | 76.5 | 0.868 (0.821 to 0.912) | 0.746; 0.878 | 0.598 (0.510 to 0.673) |
| Recorded race and ethnicity: Asian | 136 | 82.4 | 0.866 (0.786 to 0.931) | 0.779; 0.899 | 0.562 (0.425 to 0.678) |
| Recorded race and ethnicity: Other or unknown | 171 | 76.0 | 0.892 (0.844 to 0.937) | 0.799; 0.909 | 0.659 (0.519 to 0.748) |

The clinical models were refitted out of fold in all patients and evaluated within each subgroup. The partial correlation used the clinical covariates and care setting × diabetes indicators, rebuilt within each subgroup and without sex in the subgroups by sex. Prior heart failure is ICD-10 I50 or ICD-9 428 on an admission discharged before the ECG. Race and ethnicity are the most frequent value recorded over the patient's admissions, and other or unknown includes patients with none recorded.

AUROC, area under the receiver operating characteristic curve; BMI, body mass index; ECG, electrocardiogram; eGFR, estimated glomerular filtration rate; ICD-9, International Classification of Diseases, Ninth Revision; ICD-10, International Classification of Diseases, Tenth Revision; MIMIC-IV, Medical Information Mart for Intensive Care IV; NT-proBNP, N-terminal pro-B-type natriuretic peptide; SBP, systolic blood pressure; T2DM, type 2 diabetes mellitus.

### Supplementary Table 8. Echocardiography in MIMIC-IV patients with diabetes and in all patients.

#### a. Ejection fraction below 50%.

| Ejection fraction <50%: model | AUROC | Gain (95% CI) |
| --- | --- | --- |
| Patients with diabetes (n = 1,536, 465 below 50%): clinical + automated ECG measurements | 0.739 | — |
| Patients with diabetes: + the ECG estimate | 0.798 | 0.059 (0.040 to 0.078) |
| All patients (n = 6,066, 1,592 below 50%): clinical + automated ECG measurements | 0.746 | — |
| All patients: + the ECG estimate | 0.806 | 0.060 (0.050 to 0.070) |
| All patients: + measured log NT-proBNP instead (reference) | 0.826 | 0.080 (0.069 to 0.091) |
| All patients, with measured NT-proBNP in both models: + the ECG estimate | 0.842 | 0.016 (0.012 to 0.020) |
| NT-proBNP <300 pg/mL (n = 1,263, 67 below 50%), with measured NT-proBNP in both models: + the ECG estimate | 0.680 | 0.036 (0.008 to 0.067) |

Beyond clinical + automated ECG measurements, the odds ratio for ejection fraction <50% per SD of the ECG estimate was 2.46 (2.07 to 2.92) in patients with diabetes and 2.67 (2.45 to 2.92) in all patients, and 1.94 (1.76 to 2.13) in all patients with measured NT-proBNP also in the model. The partial rank correlation with ejection fraction was −0.310 (−0.357 to −0.262), −0.273 (−0.297 to −0.247), and −0.164 (−0.189 to −0.138) in the same three analyses.

#### b. Partial rank correlation with echocardiographic measures.

| Partial rank correlation with the ECG estimate | Patients with diabetes: n | Patients with diabetes: adjusted for clinical + automated | All patients: n | All patients: adjusted for clinical + automated ECG | All patients: also adjusted for measured NT-proBNP |
| --- | --- | --- | --- | --- | --- |

| | | **ECG** | | | |
|---|---|---|---|---|---|
| Left atrial dimension | 1,489 | 0.250 (0.200 to 0.299) | 5,849 | 0.295 (0.269 to 0.319) | 0.205 (0.179 to 0.230) |
| Mean E/e′ | 963 | 0.357 (0.295 to 0.420) | 3,741 | 0.372 (0.342 to 0.401) | 0.282 (0.251 to 0.313) |
| TR velocity | 1,181 | 0.182 (0.124 to 0.239) | 4,740 | 0.171 (0.143 to 0.198) | 0.053 (0.022 to 0.081) |
| Aortic root diameter (comparison) | — | — | 5,815 | −0.032 (−0.058 to −0.007) | — |

Of the 13,818 patients, 6,456 had an echocardiogram within 7 days of the ECG, with a median NT-proBNP of 1,561 pg/mL against 314 pg/mL in those without one. Ejection fraction was recorded as a single value in 2,373 patients, as a range below 100% in 1,816, and as a lower bound only or in another form in 1,877.

Echocardiographic values outside plausible ranges were set to missing; a measure recorded more than once was set to the median; and ejection fraction was set to the lower bound when a range was reported. Missing body surface area and automated ECG measurements were filled with the median of the training folds for the logistic models and of the analyzed patients for the partial correlations, with an indicator for each input that was missing. Measured NT-proBNP, where added to the adjustment, entered as a cubic in its rank, and the reference model that used it instead of the ECG estimate used log NT-proBNP. Analyses with measured NT-proBNP and the aortic root comparison were run only in all patients; the others were run in patients with diabetes and in all patients. Odds ratios per standard deviation of the estimate were estimated from an unpenalized logistic model fitted to all patients in a group.

AUROC, area under the receiver operating characteristic curve; E/e′, ratio of early mitral inflow velocity to early diastolic mitral annular velocity; ECG, electrocardiogram; MIMIC-IV, Medical Information Mart for Intensive Care IV; NT-proBNP, N-terminal pro-B-type natriuretic peptide; SD, standard deviation; TR, tricuspid regurgitation.

### Supplementary Figures

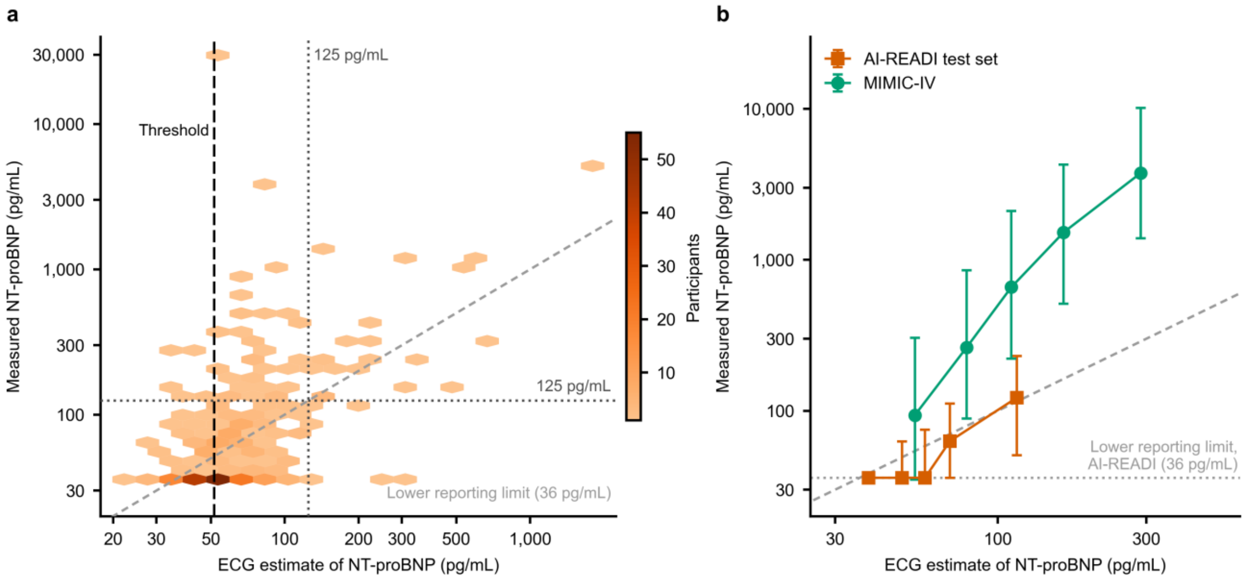


**Supplementary Fig. 1 Measured NT-proBNP against the ECG estimate in the test set and in MIMIC-IV. a**, The 339 AI-READI test-set participants on logarithmic axes, with each hexagon shaded by the number of participants. The gray dashed line marks equal values, the dotted lines mark 125 pg/mL, and the black dashed line marks the threshold chosen in development. Values at the lower reporting limit were recorded as 36 pg/mL. Agreement statistics are in Supplementary Table 2c. **b**, Median measured NT-proBNP with its interquartile range against the median ECG estimate in quintiles of the estimate, in the AI-READI test set and in MIMIC-IV, on logarithmic axes. The dashed line marks equal values, and the dotted line marks the lower reporting limit. ECG indicates electrocardiogram; MIMIC-IV, Medical Information Mart for Intensive Care IV; and NT-proBNP, N-terminal pro-B-type natriuretic peptide.

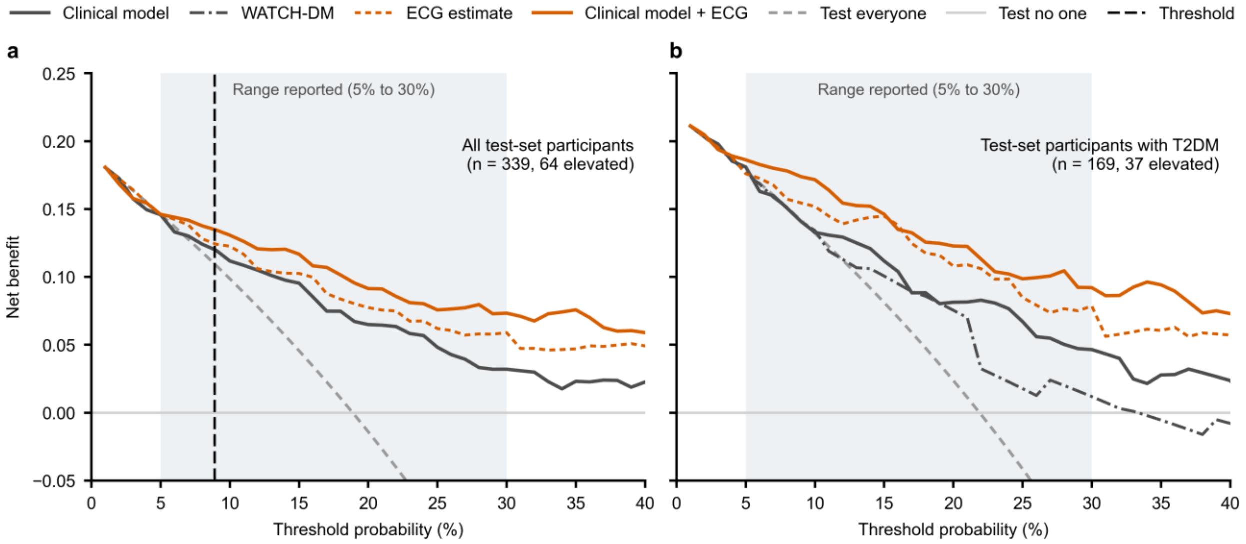


**Supplementary Fig. 2 Net benefit of testing by the ECG estimate, by the clinical model with and without it, and by WATCH-DM.** AI-READI test-set participants, all (**a**; n = 339, 64 with NT-proBNP ≥125 pg/mL) and those with T2DM (**b**; n = 169, 37 elevated). Each curve shows the net benefit of testing participants with predicted probabilities at or above each threshold, from the ECG estimate alone (short dashes), the clinical model, or the clinical model with the ECG estimate. In **b**, the dash-dotted curve is WATCH-DM, with probabilities from its logistic model fitted in development participants with T2DM. The dashed gray line is testing everyone, the light line at 0 is testing no one, and the shaded band marks the thresholds of 5% to 30% reported in the text. In **a**, the black dashed line marks 8.9%, the probability at the threshold chosen in development. Net benefits in **b** at 10%, 20%, and 30% are in Supplementary Table 6. ECG indicates electrocardiogram; NT-proBNP, N-terminal pro-B-type natriuretic peptide; and T2DM, type 2 diabetes mellitus.

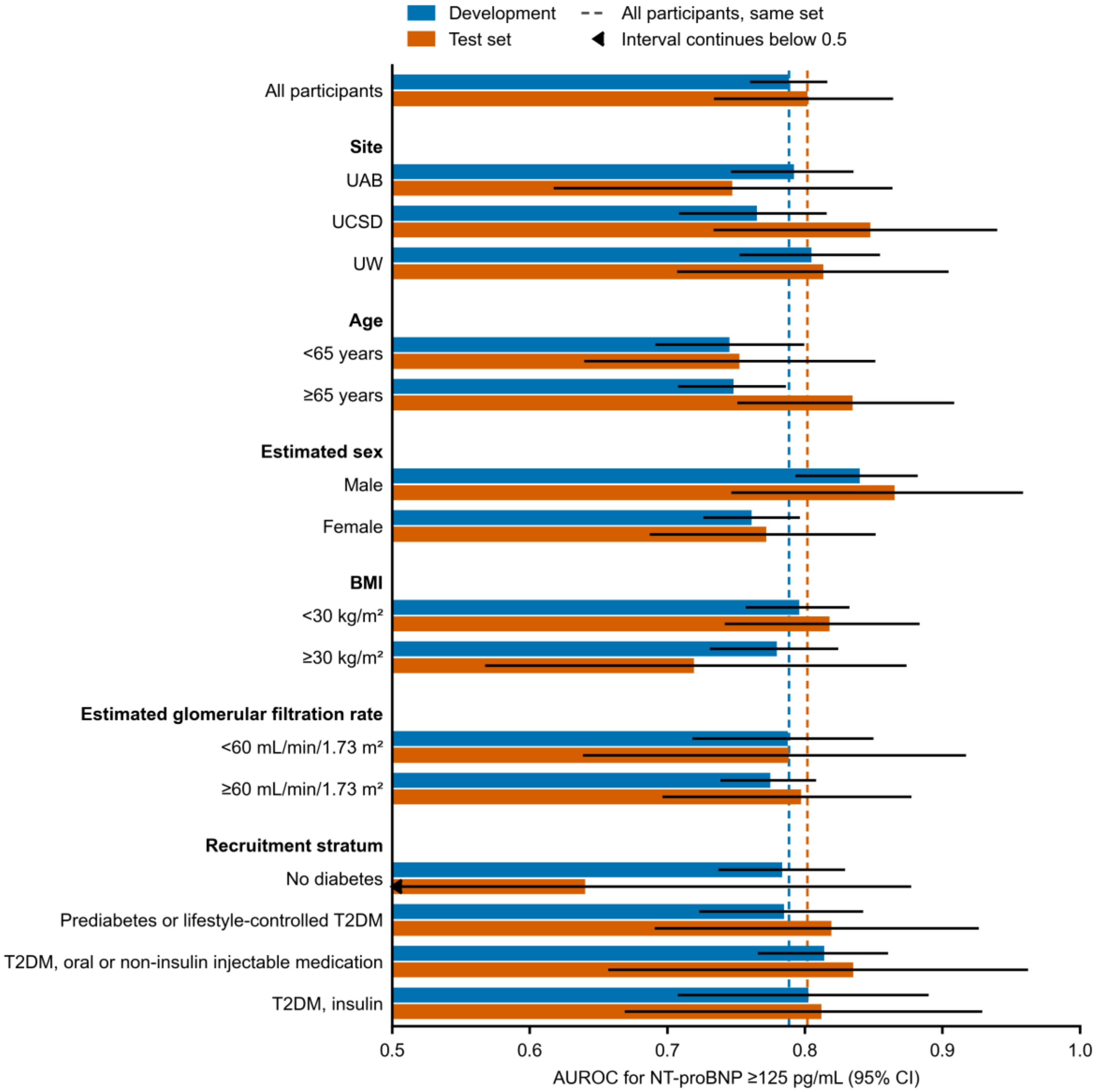


**Supplementary Fig. 3 AUROC of the ECG estimate alone by subgroup.** AUROC for NT-proBNP ≥125 pg/mL in AI-READI development participants scored out of site and in test-set participants, overall and by site, age, estimated sex, BMI, estimated glomerular filtration rate, and recruitment stratum, with 95% intervals. The axis starts at 0.5, the value expected by chance, and an arrowhead marks an interval that extends below it. Dashed lines mark the AUROC of all development (blue) and all test-set (orange) participants. Subgroup sizes, elevated values, and testing decisions are in Supplementary Table 2g. AUROC indicates area under the receiver operating characteristic curve; BMI, body mass index; ECG, electrocardiogram; NT-proBNP, N-terminal pro-B-type natriuretic peptide; T2DM, type 2 diabetes mellitus; UAB, University of Alabama at Birmingham; UCSD, University of California San Diego; and UW, University of Washington.

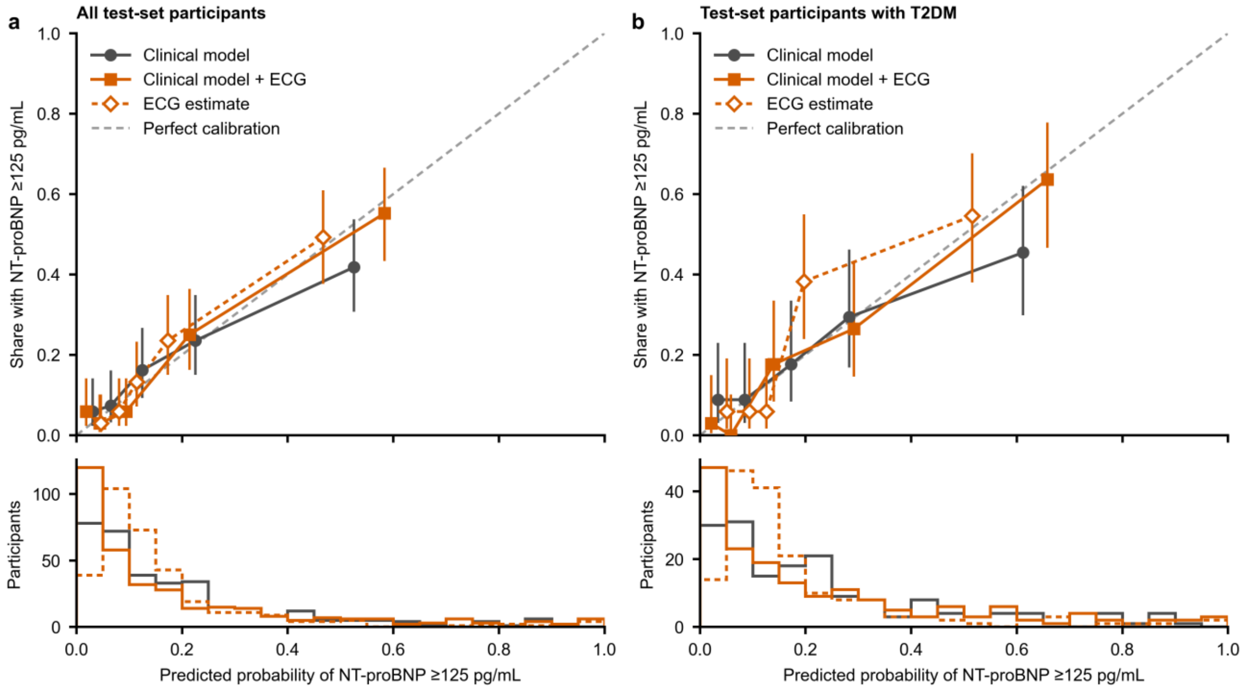


**Supplementary Fig. 4 Calibration of the ECG estimate alone and of the clinical model with and without the ECG in the test set.** AI-READI test-set participants, all (**a**; n = 339, 64 with NT-proBNP ≥125 pg/mL) and those with T2DM (**b**; n = 169, 37 elevated), scored by the models fitted on all development participants. Each point represents a predicted probability quintile, with the share of participants with NT-proBNP ≥125 pg/mL and its 95% confidence interval plotted against the mean predicted probability. The dashed gray line indicates perfect calibration, and the histogram below each panel shows the predicted probabilities in 0.05-point bins. Calibration slopes are in Supplementary Table 2f. ECG indicates electrocardiogram; NT-proBNP, N-terminal pro-B-type natriuretic peptide; and T2DM, type 2 diabetes mellitus.

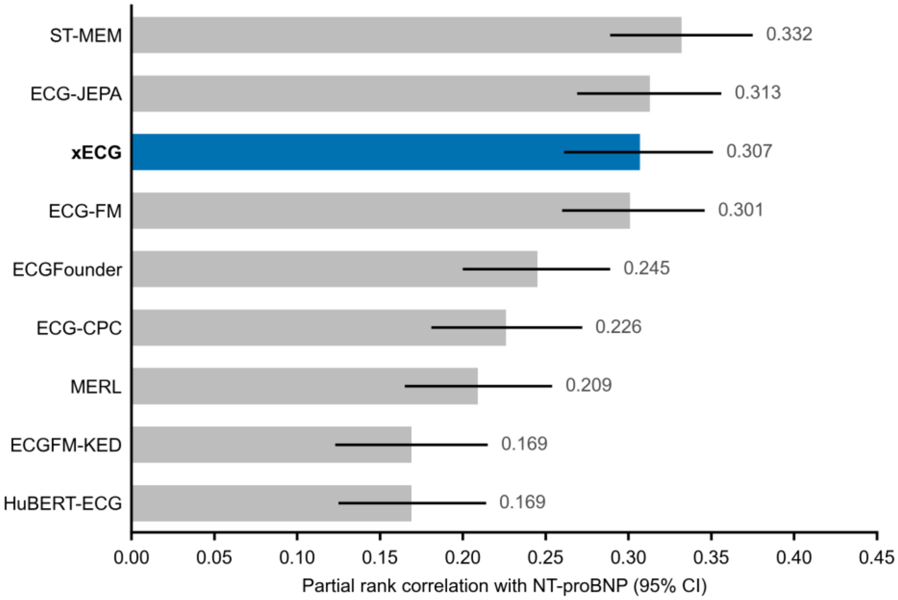


**Supplementary Fig. 5 Partial correlation with NT-proBNP of nine ECG foundation models.** Partial rank correlation with NT-proBNP after adjustment for the clinical model in the 1,848 AI-READI development participants scored out of site, for the nine foundation models of Supplementary Table 5, each with the same linear head and design, with 95% intervals. The model used in this study is shown in blue. ECG indicates electrocardiogram, and NT-proBNP, N-terminal pro-B-type natriuretic peptide.

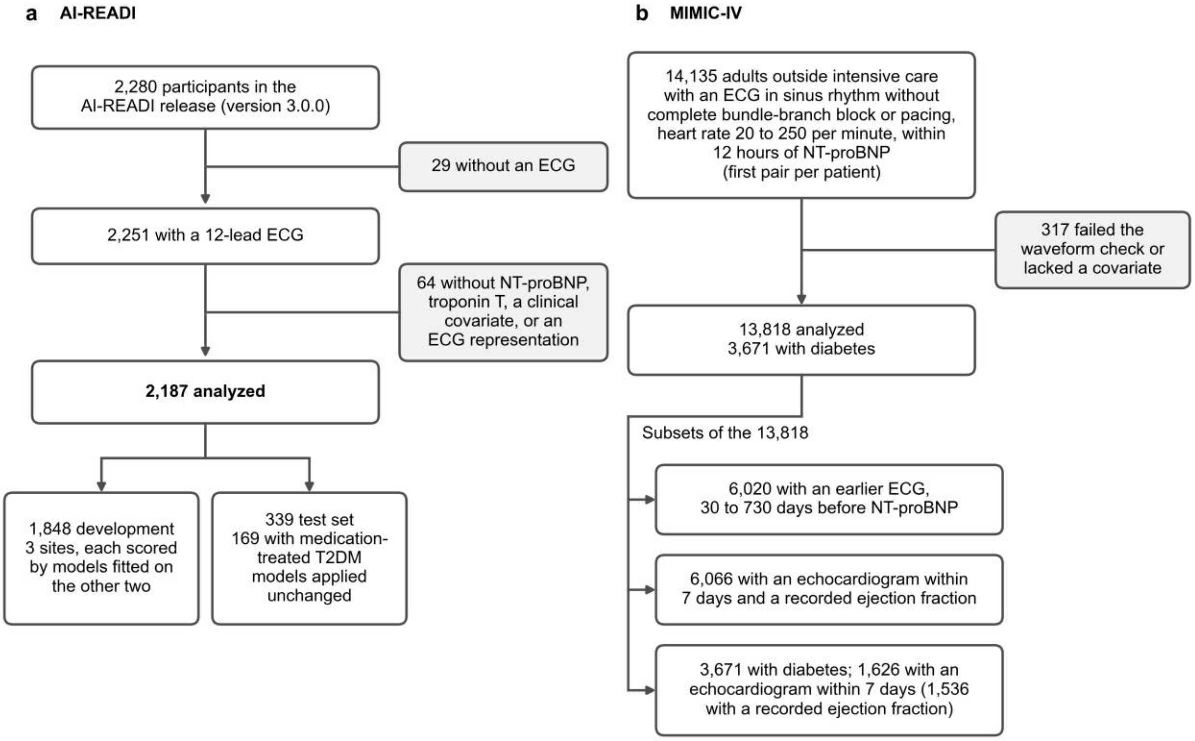



**Supplementary Fig. 6 Participants and patients in each analysis.** **a**, AI-READI participants. **b**, MIMIC-IV patients, with the subsets used in individual analyses below the analyzed patients. ECG indicates electrocardiogram; MIMIC-IV, Medical Information Mart for Intensive Care IV; NT-proBNP, N-terminal pro-B-type natriuretic peptide; and T2DM, type 2 diabetes mellitus.
